# Feasibility, Acceptability and Safety of Cognitive Bias Modification Utilised to Rectify Errors for Depression (CURED): A Double-Blind Randomised Controlled Trial

**DOI:** 10.64898/2026.12.24.26371424

**Authors:** Kaan Alp Karamanlı, Jonas Everaert, Iulia Ceachir, Salma Al-Jaboby, Amelia Hardman, Zeqi Jia, Jessica John, Pui Ying Cheryl Leung, Sarah Markham, Hannah Moloney, Sze Yin Wong, Mingke Xin, Xiaojing Zhu, Emre Unal, Sukhi Shergill, Jenny Yiend

## Abstract

**Background:** Cognitive Bias Modification Utilised to Rectify Errors for Depression (CURED) targets depression-related cognitive errors. We evaluated its feasibility and acceptability before definitive efficacy testing.

**Methods:** In this double-blind randomised feasibility trial (ISRCTN51689816), adults with depressive symptoms were allocated 1:1 to CURED (*n* = 30) or procedurally matched neutral training (*n* = 29). Training was delivered through six weekly mailed booklets with remote support. Main assessments occurred at baseline, six and 12 weeks. Outcomes included feasibility, acceptability, safety and blinding integrity. Baseline-adjusted mixed models estimated exploratory clinical and cognitive effects.

**Results:** Recruitment reached 59 of 60 planned participants. Retention was 94.9% at six weeks and 83.1% at 12 weeks. Records for at least five sessions were available for 86.7% of CURED participants and 69.0% of controls. Exit ratings of experience and manageability were similar between groups. Credibility and expectancy were similar across assessments in CURED and declined in controls. Nine formally recorded non-serious adverse events were judged unrelated to trial participation. No serious adverse events were reported. At 12 weeks, 65.4% of CURED and 78.3% of control respondents correctly guessed allocation, with accuracy above chance in the control arm. Exploratory estimates favoured CURED for interpretation bias (Hedges’ *g* = 0.46–0.61 at six weeks and 0.08–0.56 at 12 weeks) and symptoms (*g* = 0.23–0.32 and 0.25–0.39, respectively). Most 95% confidence intervals spanned zero.

**Conclusions:** Findings support the feasibility, acceptability, and safety of CURED. Comparator credibility and blinding warrant refinement before a definitive trial of digital delivery.

## Introduction

Depression remains one of the leading causes of global disability despite decades of intervention efforts (World Health Organization, 2017). Although evidence-based psychological treatments, including cognitive behavioural therapy (CBT), are available, access remains limited (Layard & Clark, 2015). Shortage of adequately trained clinicians remains the main constraint on treatment access (Layard & Clark, 2015), motivating the development of scalable, low-intensity interventions that could broaden access and complement existing care.

Cognitive Bias Modification for Interpretation (CBM-I), rooted in cognitive theories of emotional disorders (Beck, 1976; Mathews & MacLeod, 2005) and supported by an expanding body of evidence (Fodor et al., 2020; Martinelli et al., 2022), is one of the promising candidates. CBM-I is designed to shift the interpretation of emotionally ambiguous stimuli away from negative meaning and toward benign or positive interpretations (Mathews & Mackintosh, 2000; see Figure S1 for an example CBM-I item). The central role of interpretation bias (i.e., the mechanism targeted by CBM-I) has been consistently demonstrated in depression by meta-analyses on cross-sectional (Everaert et al., 2017), longitudinal (Vos et al., 2025), and experimental studies modifying interpretation bias to reduce depressive symptoms (Fodor et al., 2020; Karamanlı, Everaert, Wu, et al., 2026). Although CBM-I successfully modifies interpretation bias (Martinelli et al., 2022), meta-analytic evidence for its clinical benefits in depression remains less conclusive than that for anxiety (Fodor et al., 2020).

Much of the early development of CBM-I focused on anxiety-related concerns, with therapeutic content potentially reflecting core fears and processes specific to anxiety rather than depression (Lester et al., 2011). Cognitive bias modification for cognitive errors (CBM-errors) was subsequently developed to address the distorted thinking patterns (so-called “errors”) described in Beck’s cognitive theory of depression (Beck, 1976; Yiend et al., 2014). As well as targeting the full spectrum of depressive cognitions, training items are derived directly from clinical materials to provide maximum depression relevance (Lester et al., 2011; Yiend et al., 2014). Early studies yielded encouraging preliminary findings (Lester et al., 2011; Yiend et al., 2014), yet gains did not reliably extend to symptom improvement, underscoring the need to overcome existing limitations to achieve better therapeutic impact.

Insufficient number of sessions (i.e., one to two sessions) and relative lack of disorder-specificity of the content stand out as the main limitations of CBM-errors (Yiend et al., 2014). Indeed, the wider evidence base suggests that higher effect sizes can be obtained when a larger number of sessions (Menne-Lothmann et al., 2014) and disorder-specific therapeutic content is used (Beadel et al., 2016; Daniel et al., 2025).

To address these limitations, we extended CBM-errors into a six-session intervention called CURED (Cognitive Bias Modification Utilised to Rectify Errors for Depression) by generating new content co-created with individuals with lived experience of depression. New materials were created and evaluated by lived-experience experts and clinicians specialising in depression (Karamanlı, Everaert, Al-Jaboby, et al., 2026).

This double-blind randomised feasibility trial compared CURED with procedurally matched neutral training to assess recruitment, retention, adherence, acceptability, safety and blinding integrity. In line with feasibility trial guidance (Eldridge et al., 2016), we examined completion, variability and change in candidate measures to inform primary-outcome selection and estimated variances for sample-size planning (Leon et al., 2011).

## Methods

### Design and setting

We conducted a single-site, double-blind, parallel-group randomised feasibility trial coordinated by the Institute of Psychiatry, Psychology & Neuroscience at King’s College London, allocating participants 1:1 to CURED or neutral CBM-I training. Pen-and-paper administration was selected to allow feasibility testing to proceed independently of the regulatory approval timeline for a digital therapeutic version of CURED.

The protocol and descriptive analysis plan were published previously (Karamanlı, Yiend, et al., 2026). The trial was prospectively registered (ISRCTN51689816; 16 June 2025) and approved by the London–Fulham Research Ethics Committee (24/LO/0855; 13 March 2025). The ISRCTN record describes a feasibility aim and lists the 12-week Beck Depression Inventory-II (BDI-II) score as the primary outcome. This study reports the feasibility outcomes and summarises observed 12-week BDI-II scores by randomised group. Reporting follows the CONSORT extension for randomised pilot and feasibility trials (Eldridge et al., 2016). Participant flow and the assessment schedule are presented in Figure 1 and Table S1, respectively.

**Figure 1.**
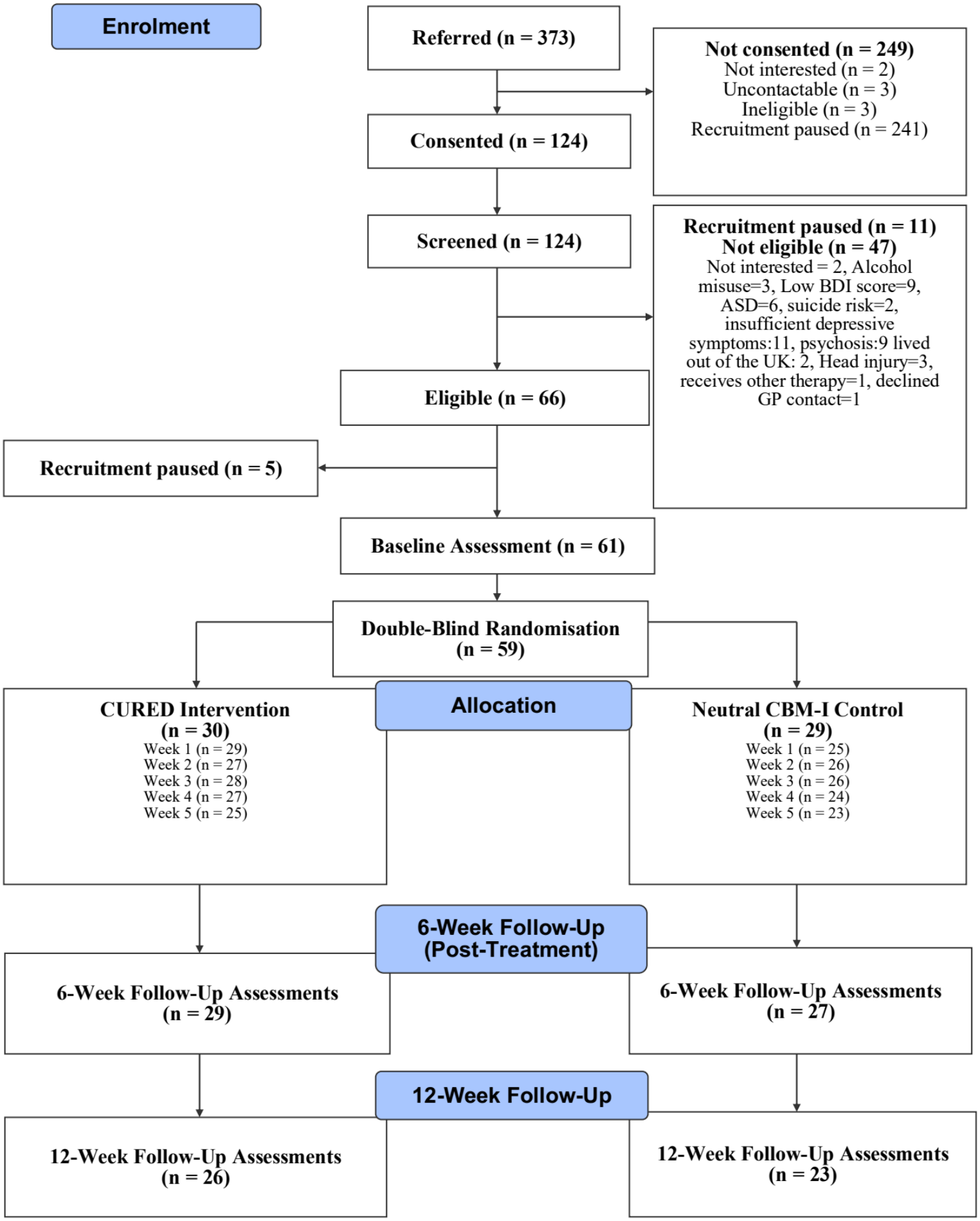
The CONSORT flow diagram of the feasibility trial procedures.

### Participants

The inclusion and exclusion criteria are detailed in S1 in the supplementary materials. The planned sample was 60 participants, 30 per arm, in line with the guidance for pilot-trial sample sizes and estimation of design parameters (Sim & Lewis, 2012; Teare et al., 2014). 59 adults with depressive symptoms were randomised to the study.

### Randomisation and blinding

An independent team, separate from participant-facing trial delivery, generated and maintained the allocation sequence in Excel using stratified block randomisation. Stratification factors were sex at birth and the number of previous depressive episodes (0, 1 or 2 or more). Allocation was held in a password-protected file accessible only to the unblinded randomisation team. This team prepared intervention/control materials in opaque, sealed envelopes identified by participant code and session number. Participant-facing researchers did not have access to the allocation file, and participants were asked not to disclose training content during research contacts. Accidental unblinding was recorded as a protocol deviation.

### Intervention and Control

The CURED intervention comprised six sessions, each containing 40 three-line scenarios presented in a booklet format. In each scenario, the ambiguity was resolved by a positive word fragment at the end of the passage, followed by a comprehension question (for a full description of the training procedure, see Yiend et al., 2014, pp. 150–151). Finally, participants generated prospective imagery related to the passage for 8 seconds (Lee et al., 2015). See Figure S1 for an example item. Intervention materials were co-developed with patient and clinician involvement.

The neutral control matched CURED’s six-session booklet format, scenario length and structure, word-fragment completion, comprehension questions and imagery instructions. Its 240 scenarios, adapted from the STOP intervention (Yiend et al., 2024), described emotionally neutral everyday activities rather than depression-related content (see Figure S2).

## Materials

The assessment schedule is presented in Table S1; instrument descriptions are provided in S2 in the supplementary materials.

### Clinical assessment and symptoms

Major depressive disorder was assessed at baseline using the relevant Mini-International Neuropsychiatric Interview module (Sheehan et al., 1998). Depressive symptoms were measured using the Beck Depression Inventory-II (Beck et al., 1996) and Patient Health Questionnaire-9 (Kroenke et al., 2001), and anxiety using the Generalised Anxiety Disorder-7 (Spitzer et al., 2006).

### Interpretation bias

The Scrambled Sentences Test assessed the tendency to construct positive versus negative sentences (Wenzlaff, 1993; Würtz et al., 2022). The Similarity Rating Test assessed endorsement of positive and negative interpretations of ambiguous scenarios (Yiend et al., 2014).

### Cognitive content and processes

Negative and positive automatic thoughts, cognitive distortions, prospective imagery and repetitive negative thinking were assessed using the Automatic Thoughts Questionnaire–Revised (Kendall et al., 1989), Cognitive Distortions Scale (Covin et al., 2011), Prospective Imagery Task (Blackwell et al., 2013) and Repetitive Thinking Questionnaire-10 (McEvoy et al., 2014), respectively.

### Quality of life, mood, and expectancy

Recovery-related quality of life was assessed using the ReQoL-20 (Keetharuth et al., 2018), perceived overall change using the Global Rating of Change (Kamper et al., 2009), and momentary happiness using a 0–100 visual analogue scale. Treatment credibility and expectancy were assessed at baseline and six weeks using six items adapted from the Credibility/Expectancy Questionnaire (CEQ; Devilly & Borkovec, 2000) scored on a uniform 1–9 response scale, with higher scores indicating greater credibility or expectancy.

### Acceptability

At the 12-week follow-up, participants in both groups were asked to rate their overall experience of the training (1 = poor, 5 = excellent) and how manageable they found it (1 = not manageable, 5 = very manageable). They also indicated whether they would use their allocated training in the future if given the opportunity (yes, maybe or no). Qualitative interviews that will be separately reported also inquired participant experience and acceptability in depth.

### Procedures

Recruitment commenced on 16 July 2025 through the South London and Maudsley NHS Foundation Trust Consent for Contact register, King’s College London research advertisements and newsletters, the McPin Foundation and website self-referrals. Interested individuals received a participant information sheet at least 24 hours before trained researchers obtained electronic consent and conducted remote screening. Eligible participants completed baseline assessments before randomisation. The final follow-up was completed on 1 June 2026. In the first three months, 55 participants were randomised against an original target of 5 per month (15 in total). The team therefore reached capacity and randomisation was paused from 3 October 2025 to 28 January 2026.

Assessments occurred at baseline, six and 12 weeks, with brief weekly assessments during training. Questionnaires were administered through Qualtrics, with telephone or video support for technical and procedural questions at main assessments, without directing responses. Participants could continue assessments after discontinuing training, starting therapy or changing medication.

Participants completed six weekly training booklets and returned them together in a prepaid envelope. Support included an orientation call, weekly email reminders, contact following missed assessment and a week-three check-in addressing progress, safety, difficulties and wellbeing. Participants were asked to complete training and assessments in private with minimal distractions.

Adverse events were actively assessed at the week-three check-in and at exit contact and could be spontaneously reported throughout participation. Participants could receive a total of £80, paid in four separate instalments following completion of baseline, after week three assessments, immediately after completing all six treatment sessions and after follow-up.

### Data Analysis

Analyses prioritised description and estimation rather than formal efficacy hypothesis testing, in line with feasibility trial guidance (Eldridge et al., 2016). The main feasibility outcomes were recruitment (response, consent, eligibility and randomisation rates), retention, assessment completion, training adherence, acceptability, blinding integrity and safety. Feasibility indicators were summarised using counts, proportions and, where appropriate, Wilson 95% confidence intervals. Outcome-specific sample sizes and denominators were reported. Analyses were conducted in R using *lme4* (Bates et al., 2015), *lmerTest* (Kuznetsova et al., 2017) and *emmeans* (Lenth et al., 2026).

#### Feasibility

Response rate was the proportion of initial enquirers receiving first researcher contact; consent rate was the proportion contacted who consented to eligibility screening; eligibility rate was the proportion screened who met eligibility criteria; and randomisation rate was the proportion of initial enquirers subsequently randomised. An additional estimate excluded enquirers who could not be offered participation during the recruitment pause. Retention was the proportion of randomised participants remaining in the trial without withdrawal or loss to follow-up. Assessment completion was the proportion completing at least one assessment at each timepoint; the other descriptive measures were also reported for participants completing each assessment point. Training adherence was summarised using the mean (SD) number of documented sessions and the protocol threshold of ≥5/6 sessions. We have also applied an additional threshold post-hoc, adapted from the previous CBM-I trial (i.e., STOP; Yiend et al., 2024), which required completing ≥2/6 scheduled sessions.

#### Acceptability

Overall experience and manageability ratings were summarised by allocation using means and standard deviations. Responses about future use were summarised using counts and percentages.

#### Blinding

Allocation guesses at 12 weeks were cross-tabulated against actual allocation, with correct guesses reported as counts and percentages by group. Documented participant and researcher unblinding incidents were described separately. As descriptive differences observed in participants’ accurate guesses of their assigned condition, we used two-sided exact binomial tests post-hoc to compare the proportion of correct guesses at 12 weeks with 50% chance, overall and separately by randomised arm. CEQ subscale scores were summarised separately by allocation at baseline and post-treatment using means and SDs. Exploratory mixed models estimated between-group differences in change.

#### Safety

Adverse events and serious adverse events were monitored throughout participation and summarised by allocation, including frequency, severity and assessed intervention relatedness.

### Evaluation of outcome measures

Outcome suitability was assessed through missingness, score variability, floor and ceiling frequencies, and paired mean changes. Exploratory baseline-adjusted mixed models estimated between-arm differences at six and 12 weeks. We report adjusted mean differences and Hedges’ *g* with 95% confidence intervals, with positive estimates favouring CURED. Supplementary Methods S3 describes the analyses. DASS-21 and IIT data were unavailable owing to a software error.

## Results

### Descriptives

59 participants were randomised to CURED (*n* = 30) or neutral CBM-I control (*n* = 29). Mean age was 30.3 years (*SD* = 10.4; range = 19–61), and 53 participants (89.8%) were female. An MDD/MDE diagnosis was recorded for 43 participants (72.9%) and most participants reported having had two or more episodes of depression in their lifetime (*n* = 52; 88.1%). The demographic characteristics of the sample are presented in Table 1.

**Table 1.** Baseline Characteristics of Participants Overall and by Randomised Allocation.

| **Characteristic** | **Overall (*N* = 59)** | **CURED (*n* = 30)** | **Control (*n* = 29)** |
|---|---|---|---|
| Age, years, *M* (*SD*) | 30.25 (10.40) | 31.53 (11.38) | 28.93 (9.29) |
| Age range, years | 19–61 | 19–61 | 19–58 |
| **Gender** |  |  |  |
| Female | 53 (89.8) | 26 (86.7) | 27 (93.1) |
| Male | 6 (10.2) | 4 (13.3) | 2 (6.9) |
| **Ethnicity** |  |  |  |
| White | 19 (32.2) | 13 (43.3) | 6 (20.7) |
| Mixed or multiple ethnic groups | 4 (6.8) | 2 (6.7) | 2 (6.9) |
| Asian | 31 (52.5) | 14 (46.7) | 17 (58.6) |
| Black | 4 (6.8) | 0 (0.0) | 4 (13.8) |
| Other ethnic group | 1 (1.7) | 1 (3.3) | 0 (0.0) |
| **Major depressive episode recorded** |  |  |  |
| Yes | 43 (72.9) | 24 (80.0) | 19 (65.5) |
| No | 16 (27.1) | 6 (20.0) | 10 (34.5) |
| **Education** |  |  |  |
| Secondary education | 7 (11.9) | 3 (10.0) | 4 (13.8) |
| Associate degree | 1 (1.7) | 1 (3.3) | 0 (0.0) |
| Bachelor’s degree | 14 (23.7) | 6 (20.0) | 8 (27.6) |
| Master’s degree | 29 (49.2) | 16 (53.3) | 13 (44.8) |
| Doctorate | 5 (8.5) | 3 (10.0) | 2 (6.9) |
| Other | 3 (5.1) | 1 (3.3) | 2 (6.9) |
| **Employment** |  |  |  |
| Employed full-time | 17 (28.8) | 10 (33.3) | 7 (24.1) |
| Employed part-time | 6 (10.2) | 3 (10.0) | 3 (10.3) |
| Self-employed | 1 (1.7) | 0 (0.0) | 1 (3.4) |
| Unemployed | 8 (13.6) | 4 (13.3) | 4 (13.8) |
| Student | 24 (40.7) | 12 (40.0) | 12 (41.4) |
| Retired | 1 (1.7) | 0 (0.0) | 1 (3.4) |
| Other | 2 (3.4) | 1 (3.3) | 1 (3.4) |
| **Marital status** |  |  |  |
| Single | 46 (78.0) | 22 (73.3) | 24 (82.8) |
| Married | 7 (11.9) | 5 (16.7) | 2 (6.9) |
| Divorced | 1 (1.7) | 1 (3.3) | 0 (0.0) |
| Other | 5 (8.5) | 2 (6.7) | 3 (10.3) |
| **Annual household income** |  |  |  |
| Less than £20,000 | 12 (20.3) | 3 (10.0) | 9 (31.0) |
| £20,000–£39,999 | 21 (35.6) | 11 (36.7) | 10 (34.5) |
| £40,000–£59,999 | 14 (23.7) | 9 (30.0) | 5 (17.2) |
| £60,000–£79,999 | 6 (10.2) | 3 (10.0) | 3 (10.3) |
| £80,000–£99,999 | 3 (5.1) | 2 (6.7) | 1 (3.4) |
| £100,000 or more | 3 (5.1) | 2 (6.7) | 1 (3.4) |

*Note.* Values are *n* (%) unless otherwise indicated. Percentages use the column denominators (59, 30 and 29); demographic data were complete. Percentages may not sum to 100 because of rounding. The clinical source records a major depressive episode, not a major depressive disorder diagnosis. *M* = mean; *SD* = standard deviation.

### Feasibility

Recruitment reached 59 of the planned 60 participants (98.3%). All 373 initial enquirers, predominantly self-referrals, received researcher contact, and 124 consented (33.2%). Of those screened, 66 were eligible (53.2%), and 59 participants were randomised, representing 15.8% of initial enquirers. When 241 enquirers (64.6%) who could not be offered participation due to the recruitment pause were excluded, the randomisation rate was 44.7% (59/132). Participant flow and feasibility rates are presented in Figure 1 and Table 2, respectively.

**Table 2.** Overall feasibility outcomes.

| **Metric** | ***n/N*** | **%** |
|---|---|---|
| Response rate | 373/373 | 100.0 |
| Consent rate | 124/373 | 33.2 |
| Eligibility rate | 66/124 | 53.2 |
| Randomisation rate (all 373 initial enquiries) | 59/373 | 15.8 |
| Randomisation rate (excluding 241 pause-related deferrals) | 59/132 | 44.7 |
| Retention at six weeks | 56/59 | 94.9 |
| Retention at 12 weeks | 49/59 | 83.1 |
| Assessment completion at six weeks | 56/59 | 94.9 |
| Assessment completion at 12 weeks | 49/59 | 83.1 |

Retention and completion of at least one assessment were both 56/59 at six weeks (94.9%, 95% CI [86.1%, 98.3%]) and 49/59 at 12 weeks (83.1%, 95% CI [71.5%, 90.5%]). Weekly assessment completion ranged from 81.4% to 91.5% (Table S2). The protocol threshold of ≥5/6 sessions was met by 26/30 CURED participants (86.7%) and 20/29 controls (69.0%; Table S3). Under the additional threshold of completing ≥2/6 sessions, corresponding figures were 27/30 (90.0%) for CURED and 21/29 (72.4%) for control. Protocol deviations and other logged procedural incidents, including their consequences and actions taken, are summarised in Table S16.

### Acceptability

At 12 weeks, mean overall positive experience ratings were 3.46 (*SD* = 0.90) in CURED and 3.57 (*SD* = 0.99) in control. Mean manageability ratings were 3.85 (*SD* = 0.92) and 3.65 (*SD* = 0.88), respectively. Regarding whether participants would use the allocated condition in the future if given the opportunity, 14/26 (53.8%) answered ‘maybe’ and 8/26 (30.8%) ‘yes’ among CURED respondents; 8/23 (34.8%) answered ‘maybe’ and 6/23 (26.1%) answered ‘yes’ in the control condition (Table S12).

### Blinding Integrity, Credibility and Expectancy

49 participants provided allocation guesses at 12 weeks. 17 of 26 CURED participants (65.4%) and 18 of 23 controls (78.3%) guessed correctly, giving 35/49 correct guesses overall (71.4%). Two-sided exact binomial tests showed that accuracy was significantly above 50% chance for overall (*p* = .004) and control arm (*p* = .011) but not for the CURED arm (*p* = .169). Three accidental researcher unblinding incidents were reported. These were due to participants asking about the imagery cues in the training booklets specifically, which hinted that they could be in the control condition. No participant unblinding or emergency unblinding incidents were reported. Credibility and expectancy were similar at baseline and six weeks in CURED and declined in control (Tables 3 and S11).

### Safety

Nine non-serious adverse events were recorded (five in CURED and four in control), all judged unrelated to trial participation. Events included worsening mood or anxiety, stress, sleep difficulties, acute physical illness, and postoperative pain and wound infection after planned surgery (Table S15). No serious adverse events were reported.

At the week-three check-in, two participants reported sadness while answering assessment questions and one reported anxiety about completing assessments during work hours. All three wished to continue and reported no ongoing concerns at subsequent contact.

### Evaluation of Outcome Measures

Table 3 presents observed scores and baseline-adjusted between-group estimates. Figure 2 shows observed mean trajectories by arm for selected outcomes.

**Figure 2.**
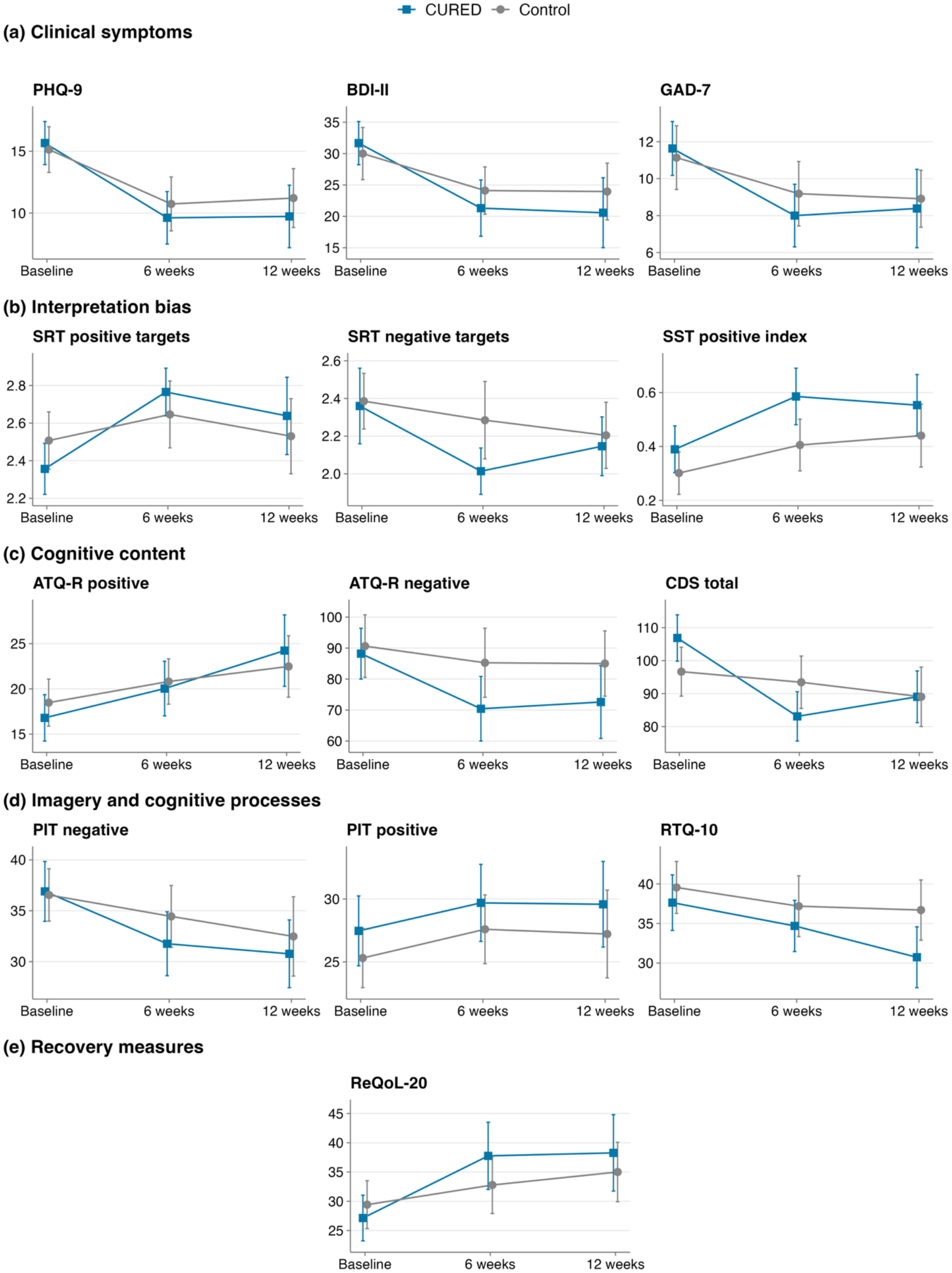
Observed Mean Trajectories of Selected Outcome measures by Randomised Allocation. *Note.* Points represent observed, unadjusted group means at baseline, six weeks (post-treatment) and 12 weeks (follow-up). Error bars indicate 95% confidence intervals for group means, calculated using available observations at each assessment. Blue squares denote CURED and grey circles denote control. Outcome-specific sample sizes are reported in Table 3. PHQ-9 = Patient Health Questionnaire-9; BDI-II = Beck Depression Inventory-II; GAD-7 = Generalised Anxiety Disorder-7; SRT = Similarity Rating Test; SST = Scrambled Sentences Test; ATQ-R = Automatic Thoughts Questionnaire–Revised; CDS = Cognitive Distortions Scale; PIT = Prospective Imagery Task; RTQ-10 = Repetitive Thinking Questionnaire-10; ReQoL-20 = Recovering Quality of Life-20.

**Table 3.** Descriptive Statistics and Exploratory Baseline-Adjusted Differences by Allocation and Assessment.

| **Measure** | **Assessment** | **CURED** |  |  | **Control** |  |  | **Adjusted between-group comparison** |  |  |  |
|  |  | *n* | *M* | *SD* | *n* | *M* | *SD* | *MD* | 95% CI for MD | *g* | 95% CI for g |
|---|---|---|---|---|---|---|---|---|---|---|---|
| **Clinical measures** |  |  |  |  |  |  |  |  |  |  |  |
| PHQ-9 | Baseline | 30 | 15.67 | 4.66 | 29 | 15.14 | 4.86 |  |  |  |  |
|  | 6 weeks | 29 | 9.62 | 5.58 | 27 | 10.74 | 5.51 | 1.09 | [−1.75, 3.92] | 0.23 | [−0.36, 0.81] |
|  | 12 weeks | 26 | 9.73 | 6.26 | 23 | 11.22 | 5.50 | 1.40 | [−1.52, 4.33] | 0.29 | [−0.32, 0.90] |
| BDI-II | Baseline | 30 | 31.67 | 9.22 | 29 | 30.00 | 10.92 |  |  |  |  |
|  | 6 weeks | 29 | 21.31 | 11.78 | 27 | 24.11 | 9.52 | 3.27 | [−1.97, 8.51] | 0.32 | [−0.19, 0.83] |
|  | 12 weeks | 26 | 20.58 | 13.79 | 23 | 23.96 | 10.46 | 4.00 | [−1.40, 9.40] | 0.39 | [−0.14, 0.92] |
| GAD-7 | Baseline | 30 | 11.63 | 3.91 | 29 | 11.14 | 4.53 |  |  |  |  |
|  | 6 weeks | 29 | 8.00 | 4.46 | 27 | 9.19 | 4.40 | 1.35 | [−0.76, 3.45] | 0.31 | [−0.18, 0.81] |
|  | 12 weeks | 26 | 8.38 | 5.25 | 23 | 8.91 | 3.57 | 1.06 | [−1.11, 3.23] | 0.25 | [−0.26, 0.75] |
| **Interpretation bias measures** |  |  |  |  |  |  |  |  |  |  |  |
| SST positive index | Baseline | 29 | 0.39 | 0.23 | 28 | 0.30 | 0.20 |  |  |  |  |
|  | 6 weeks | 29 | 0.59 | 0.28 | 26 | 0.41 | 0.24 | 0.13 | [−0.01, 0.28] | 0.61 | [−0.03, 1.26] |
|  | 12 weeks | 26 | 0.55 | 0.28 | 21 | 0.44 | 0.26 | 0.04 | [−0.11, 0.19] | 0.18 | [−0.50, 0.86] |
| SRT positive target | Baseline | 30 | 2.36 | 0.36 | 28 | 2.51 | 0.39 |  |  |  |  |
|  | 6 weeks | 29 | 2.77 | 0.33 | 26 | 2.65 | 0.44 | 0.18 | [−0.05, 0.40] | 0.46 | [−0.12, 1.04] |
|  | 12 weeks | 26 | 2.64 | 0.51 | 23 | 2.53 | 0.46 | 0.22 | [−0.02, 0.45] | 0.56 | [−0.04, 1.17] |
| SRT negative target | Baseline | 30 | 2.36 | 0.54 | 28 | 2.39 | 0.38 |  |  |  |  |
|  | 6 weeks | 29 | 2.01 | 0.32 | 26 | 2.28 | 0.51 | 0.26 | [0.05, 0.47] | 0.55 | [0.11, 0.99] |
|  | 12 weeks | 26 | 2.15 | 0.39 | 23 | 2.20 | 0.41 | 0.04 | [−0.18, 0.26] | 0.08 | [−0.39, 0.54] |
| **Cognitive content measures** |  |  |  |  |  |  |  |  |  |  |  |
| ATQ-R positive | Baseline | 30 | 16.80 | 6.86 | 29 | 18.48 | 6.84 |  |  |  |  |
|  | 6 weeks | 29 | 20.03 | 7.92 | 27 | 20.81 | 6.34 | −0.47 | [−4.15, 3.21] | −0.07 | [−0.60, 0.46] |
|  | 12 weeks | 26 | 24.23 | 9.77 | 23 | 22.48 | 7.86 | 1.45 | [−2.36, 5.26] | 0.21 | [−0.34, 0.76] |
| ATQ-R negative | Baseline | 30 | 88.20 | 21.96 | 29 | 90.62 | 26.56 |  |  |  |  |
|  | 6 weeks | 29 | 70.41 | 27.40 | 27 | 85.26 | 28.20 | 11.84 | [0.02, 23.65] | 0.48 | [0.001, 0.96] |
|  | 12 weeks | 26 | 72.58 | 29.10 | 23 | 85.00 | 24.34 | 10.19 | [−2.07, 22.46] | 0.41 | [−0.08, 0.91] |
| CDS total | Baseline | 30 | 106.87 | 18.80 | 29 | 96.66 | 19.49 |  |  |  |  |
|  | 6 weeks | 29 | 83.10 | 19.67 | 27 | 93.44 | 20.08 | 17.11 | [8.51, 25.71] | 0.88 | [0.44, 1.33] |
|  | 12 weeks | 26 | 89.04 | 19.41 | 23 | 89.04 | 20.83 | 8.81 | [−0.16, 17.78] | 0.45 | [−0.01, 0.92] |
| CDS interpersonal | Baseline | 30 | 52.77 | 9.32 | 29 | 48.28 | 10.12 |  |  |  |  |
|  | 6 weeks | 29 | 40.76 | 10.74 | 27 | 44.81 | 10.85 | 6.76 | [1.90, 11.62] | 0.69 | [0.19, 1.18] |
|  | 12 weeks | 26 | 42.88 | 11.01 | 23 | 44.96 | 10.65 | 5.61 | [0.53, 10.69] | 0.57 | [0.05, 1.08] |
| CDS achievement | Baseline | 30 | 54.10 | 10.43 | 29 | 48.38 | 10.70 |  |  |  |  |
|  | 6 weeks | 29 | 42.34 | 10.11 | 27 | 48.63 | 11.00 | 10.14 | [5.61, 14.68] | 0.95 | [0.52, 1.37] |
|  | 12 weeks | 26 | 46.15 | 10.59 | 23 | 44.09 | 11.10 | 2.93 | [−1.84, 7.69] | 0.27 | [−0.17, 0.72] |
| PIT negative | Baseline | 30 | 36.90 | 7.87 | 29 | 36.55 | 6.75 |  |  |  |  |
|  | 6 weeks | 29 | 31.76 | 8.25 | 27 | 34.44 | 7.68 | 2.23 | [−1.27, 5.73] | 0.30 | [−0.17, 0.77] |
|  | 12 weeks | 26 | 30.77 | 8.24 | 23 | 32.48 | 9.01 | 2.08 | [−1.58, 5.75] | 0.28 | [−0.21, 0.77] |
| PIT positive | Baseline | 30 | 27.47 | 7.43 | 29 | 25.31 | 6.19 |  |  |  |  |
|  | 6 weeks | 29 | 29.69 | 8.04 | 27 | 27.59 | 6.90 | 1.16 | [−2.81, 5.12] | 0.17 | [−0.40, 0.74] |
|  | 12 weeks | 26 | 29.58 | 8.41 | 23 | 27.22 | 8.06 | 1.73 | [−2.35, 5.81] | 0.25 | [−0.34, 0.84] |
| **Cognitive process measure** |  |  |  |  |  |  |  |  |  |  |  |
| RTQ-10 | Baseline | 30 | 37.63 | 9.39 | 29 | 39.55 | 8.63 |  |  |  |  |
|  | 6 weeks | 29 | 34.69 | 8.50 | 27 | 37.19 | 9.71 | 0.60 | [−3.20, 4.40] | 0.07 | [−0.35, 0.48] |
|  | 12 weeks | 26 | 30.73 | 9.53 | 23 | 36.70 | 8.80 | 4.21 | [0.19, 8.24] | 0.46 | [0.02, 0.90] |
| **Recovery measure** |  |  |  |  |  |  |  |  |  |  |  |
| ReQoL-20 | Baseline | 30 | 27.13 | 10.46 | 29 | 29.41 | 10.76 |  |  |  |  |
|  | 6 weeks | 29 | 37.76 | 15.11 | 27 | 32.78 | 12.31 | 5.62 | [−0.56, 11.80] | 0.52 | [−0.05, 1.10] |
|  | 12 weeks | 26 | 38.27 | 16.17 | 23 | 35.00 | 11.74 | 4.47 | [−2.00, 10.94] | 0.42 | [−0.19, 1.02] |
| **Credibility and Expectancy** |  |  |  |  |  |  |  |  |  |  |  |
| CEQ credibility | Baseline | 30 | 5.20 | 1.21 | 29 | 4.69 | 1.10 |  |  |  |  |
|  | 6 weeks | 29 | 5.29 | 1.61 | 27 | 3.42 | 1.91 |  |  |  |  |
| CEQ expectancy | Baseline | 30 | 4.88 | 1.24 | 29 | 4.38 | 1.25 |  |  |  |  |
|  | 6 weeks | 29 | 5.13 | 1.60 | 27 | 3.15 | 1.78 |  |  |  |  |

*Note.* Descriptive scores are unadjusted; n denotes outcome-specific observed counts. Six weeks denotes post-treatment and 12 weeks follow-up. Blank model-result cells indicate that no adjusted estimate is presented; CEQ is included descriptively only. SST is the proportion of positive valid responses. Adjusted estimates are exploratory and derive from baseline-adjusted linear mixed models. Positive MD and g values favour CURED. MD confidence intervals use the Kenward–Roger adjustment. Hedges’ g uses the pooled within-arm baseline SD and small-sample correction; its approximate CIs rescale the MD intervals while treating that SD as fixed. Values are rounded to two decimals, with an additional decimal where needed to preserve a nonzero CI limit. MD = adjusted mean difference; CI = confidence interval; PHQ-9 = Patient Health Questionnaire-9; BDI-II = Beck Depression Inventory-II; GAD-7 = Generalised Anxiety Disorder-7; SST = Scrambled Sentences Test; SRT = Similarity Rating Test; ATQ-R = Automatic Thoughts Questionnaire–Revised; CDS = Cognitive Distortions Scale; PIT = Prospective Imagery Task; RTQ-10 = Repetitive Thinking Questionnaire-10; ReQoL-20 = Recovering Quality of Life-20; CEQ = Credibility/Expectancy Questionnaire

#### Clinical Symptoms

For PHQ-9, *g* was 0.23 (95% CI [−0.36, 0.81]; MD = 1.09 points) at six weeks and 0.29 (95% CI [−0.32, 0.90]; MD = 1.40 points) at 12 weeks. GAD-7 estimates were 0.31 (95% CI [−0.18, 0.81]; MD = 1.35 points) and 0.25 (95% CI [−0.26, 0.75]; MD = 1.06 points), respectively. For BDI-II, *g* was 0.32 (95% CI [−0.19, 0.83]; MD = 3.27 points) at six weeks and 0.39 (95% CI [−0.14, 0.92]; MD = 4.00 points) at 12 weeks. All clinical effect-size intervals included zero.

#### Interpretation Bias

For SRT positive targets, *g* was 0.46 (95% CI [−0.12, 1.04]; MD = 0.18 points) at six weeks and 0.56 (95% CI [−0.04, 1.17]; MD = 0.22 points) at 12 weeks. Negative-target estimates were 0.55 (95% CI [0.11, 0.99]; MD = 0.26 points) and 0.08 (95% CI [−0.39, 0.54]; MD = 0.04 points), respectively. SST estimates were 0.61 (95% CI [−0.03, 1.26]; MD = 0.13) and 0.18 (95% CI [−0.50, 0.86]; MD = 0.04), with MDs expressed as differences in the positive-response proportion. All point estimates favoured CURED, although confidence intervals were broad and most included zero.

#### Cognitive Content and Processes

Six-week point estimates were largest for CDS achievement (*g* = 0.95, 95% CI [0.52, 1.37]; MD = 10.14 points) and total distortions (*g* = 0.88, 95% CI [0.44, 1.33]; MD = 17.11 points). Corresponding 12-week estimates were 0.27 (95% CI [−0.17, 0.72]; MD = 2.93 points) and 0.45 (95% CI [−0.01, 0.92]; MD = 8.81 points). Across cognitive content and process measures, most, but not all, point estimates favoured CURED, with substantial uncertainty. See Table 3 for the findings on other cognitive scales.

#### Psychosocial Outcomes

ReQoL-20 estimates favoured CURED at six weeks (*g* = 0.52, 95% CI [−0.05, 1.10]; MD = 5.62 points) and 12 weeks (*g* = 0.42, 95% CI [−0.19, 1.02]; MD = 4.47 points), although both intervals included zero. More CURED respondents reported feeling better at six weeks (48.3% vs 29.6%) and 12 weeks (57.7% vs 39.1%). Table S12 gives the full distributions.

#### Outcome Measurement and Suitability

PHQ-9, BDI-II, GAD-7 and ReQoL-20 yielded scores for 59 participants at baseline, 56 at six weeks and 49 at 12 weeks. These measures showed score variation throughout, with no more than 4.3% of respondents scoring at the scale minimum or maximum in any arm/assessment cell. No SRT scores reached the scale boundaries. SST floor frequencies reached 17.9% (5/28 controls at baseline), while RTQ-10 ceiling frequencies reached 13.8% (4/29 controls at baseline). Baseline variances, full descriptives, and missingness and floor/ceiling frequencies are reported in Tables S5–S7, respectively. Complete-pair changes and between-arm differences in change with 95% CIs are provided in Table S9; weekly PHQ-9 and mood-slider summaries are provided in Table S10.

## Discussion

This trial yielded encouraging findings on feasibility, acceptability, and safety of CURED, alongside preliminary signals of possible benefits for interpretation bias and clinical outcomes, although not powered to establish efficacy. These findings support further development towards definitive evaluation.

### Feasibility

Feasibility outcomes are central to determining whether—and how—an intervention should progress to definitive evaluation (Eldridge et al., 2016; Skivington et al., 2021). Of 373 enquiries, 59 were randomised (15.8% of all enquirers and 44.7% after excluding enquirers who were unable to progress due to the recruitment pause). Rapid early accrual suggests the referral routes were workable. The recruitment pause limits how directly the observed enquiry-to-randomisation rate can inform projections for continuous recruitment. Retention was high (94.9% and 83.1% at six and 12 weeks, respectively, 81.4% to 91.5% weekly), supporting the practicality of follow-up data collection. The adherence threshold was met by 86.7% of CURED participants and 69.0% of controls. Overall, these findings support the feasibility of recruitment and follow-up.

### Acceptability

Exit ratings at 12 week regarding positive experiences and manageability were similar across arms, and CURED respondents more often indicated openness to future use. Planned qualitative interviews, to be reported separately, will further explore participants’ experiences, barriers and facilitators to engagement. These acceptability examinations are particularly relevant as they may inform refinements to support additional improvements in uptake and engagement (Lyon & Koerner, 2016), which is an area where some self-administered interventions appear to struggle (Nwosu et al., 2022; Smith et al., 2025).

### Safety

Safety findings were provisionally reassuring: the nine formally recorded adverse events were judged unrelated to trial participation, and no serious adverse events were reported. The additional reports of assessment-related sadness and scheduling anxiety, which were described as minor at the time with no ongoing problems reported at subsequent contact, reinforce the importance of monitoring research procedures alongside intervention content. However, the small sample and limited follow-up preclude conclusions about uncommon or delayed harms.

These safety findings provide valuable direction, as potential benefits must be considered alongside risk of adverse effects (Junqueira et al., 2023). Harms remain inconsistently assessed in digital mental health research, with only 55 of 171 mental health app trials reporting adverse events, often with insufficient detail to judge intervention-related risks (Linardon et al., 2024). An absence of reported harm, however, cannot establish safety. A definitive trial should therefore prespecify relevant psychological harms, systematically solicit adverse experiences in both arms, document their severity, duration and relatedness, and establish clear escalation procedures. This approach accords with recommendations to adapt safety assessment to psychological interventions and incorporate participants’ perspectives alongside clinical judgement (Taher et al., 2024).

### Blinding

At 12 weeks, 78.3% of control respondents correctly guessed their allocation, above chance. Their credibility and expectancy ratings also declined by post-treatment. In the CBM-pa feasibility trial using the same control, allocation guesses were consistent with chance and expectancy ratings were comparable between groups (Yiend et al., 2023).

Together with these declines in control credibility and expectancy, the findings raise questions about the plausibility of the neutral comparator. However, perceived lack of benefit could itself reduce credibility and lead participants to infer that they were in the control condition, so post-treatment credibility ratings and endpoint allocation guesses cannot establish whether these differences influenced outcomes or emerged in response to them (Altman et al., 2004).

Future trials could consider alternatives such as a sham comparator (i.e., 50% positive and 50% negative endings; Blackwell et al., 2017), symptom monitoring (Silverman et al., 2026), usual care, or a practical tool that participants would otherwise use (Hallion et al., 2024). No single option is best, as the appropriate control depends on the question being asked (Blackwell et al., 2017; Hallion et al., 2024). Whether participants know they are not receiving the active training may also matter more for some questions than others. Comparator credibility therefore remains a priority, ideally with qualitative interviews also among control participants.

### Outcome Selection for Future Trials

Clinical (BDI-II, PHQ-9, GAD-7) and quality-of-life measures (ReQoL-20) yielded data with limited floor and ceiling clustering, supporting their retention as candidate outcomes for future trials. The SRT and SST each yielded 55 scores at six weeks. At 12 weeks, the SRT yielded more scoreable data (49 vs 47), and its separate targets captured different patterns for positive and negative interpretations.

It is important to consider the implications of these data for the choice of future primary outcome for any definitive trial. The study included two depression measures: BDI-II and PHQ-9. Both depression measures yielded comparable scoring and limited floor or ceiling clustering. BDI-II as a primary clinical outcome provides detailed coverage of depressive symptoms beyond that achievable by PHQ-9, including cognitive-affective features relevant to the intervention (e.g., punishment feelings and crying) and has potential to support prespecified symptom-level secondary analyses. BDI-II also yielded numerically larger exploratory effects in this study, yet these findings do not establish significant differences or superior responsiveness between measures. However, there is a balance between the ideal and the practical: the PHQ-9 is shorter, and therefore more practical for a full trial, and is used more widely across NHS services (NHS England, 2026), so it remains a practical option for brief monitoring.

### Exploratory Clinical and Cognitive Outcomes

The pattern of means on outcomes favoured the CURED arm, though most effect sizes included zero in their confidence intervals. The small-to-medium effect sizes observed for anxious and depressive symptom outcomes at six weeks (*g* = 0.23–0.32) and 12 weeks (*g* = 0.25–0.39) and medium-to-large effect sizes for interpretation bias are in line with estimates from previous meta-analyses on CBM-I for clinical populations (Fodor et al., 2020; Karamanlı, Everaert, Wu, et al., 2026; Martinelli et al., 2022). Numerically larger estimates were observed for interpretation bias at six weeks (*g* = 0.46–0.61), as well as with precedent CBM-errors studies (Lester et al., 2011; Yiend et al., 2014).

Improvements in cognitive distortions were particularly pronounced at six weeks (*g* = 0.69–0.95), although somewhat smaller at 12 weeks (*g* = 0.27–0.57). This pattern is consistent with CURED’s explicit targeting of depression-related cognitive errors through co-developed scenarios, although it does not establish that co-development or content specificity caused these differences. Estimates for negative automatic thoughts favoured CURED at six and 12 weeks (*g* = 0.48 and 0.41). For repetitive negative thinking, the estimate increased from 0.07 to 0.46, broadly consistent with previous interpretation-training studies (Hirsch et al., 2018, 2020). Findings for positive thoughts and prospective imagery were mixed.

Recovery-related quality-of-life estimates favoured CURED at both assessments (*g* = 0.52 and 0.42), with both confidence intervals spanning zero. More CURED respondents reported feeling better at both assessments. HabitWorks similarly found greater functional and self-rated global improvement, with little evidence of between-group differences in depression or anxiety symptoms (Silverman et al., 2026).

Overall, the pattern of improvement that favours the CURED group is promising and warrants a fully powered future definitive trial to determine whether CURED provides clinically meaningful and sustained benefit.

## Strengths and Limitations

Strengths of this study include its randomised design, procedurally matched comparison condition, intervention materials co-developed with people with lived experience of depression, and high retention and adherence. Evaluating trial procedures alongside candidate clinical and cognitive outcomes also identified practical priorities for subsequent research. Nevertheless, several limitations warrant consideration. The sample was selected to address feasibility rather than establish efficacy, and the exploratory between-group estimates were imprecise. Follow-up extended only to 12 weeks from baseline, approximately six weeks after treatment, limiting conclusions about durability. The predominantly female sample also limits generalisability. Furthermore, training was delivered through mailed pen-and-paper booklets with remote researcher support. The findings therefore concern this supported delivery format and cannot establish the usability, engagement or scalability of a digital version, which would arguably be the most appropriate delivery format for CURED.

## Conclusion

This trial provides preliminary support for the feasibility and acceptability of CURED, with provisionally reassuring safety findings. Exploratory clinical and cognitive estimates are promising, but they do not establish efficacy and warrant further investigation. BDI-II is a possible primary outcome for a definitive trial, although the shorter PHQ-9, which is widely used in NHS services, is a practical alternative; the variance estimates can inform sample-size planning alongside a clinically important target difference and anticipated attrition. A future definitive trial should test whether these findings translate to digital delivery, select a credible comparator appropriate to the research question, strengthen delivery and assessment procedures, recruit a more representative sample, extend follow-up and systematically monitor adverse experiences. Such evaluation would clarify whether CURED provides clinically meaningful and sustained benefit for depression.

## Supporting information

CONSORT Checklist

## Data Availability

Aggregate results are available in the manuscript and supplementary materials. Anonymised trial datasets are planned for deposit with the UK Data Service via ReShare, with a 12-month embargo as specified in the published protocol.

## Acknowledgments

We thank the trial participants and the lived-experience advisers who contributed to study design and intervention materials, including the Young Person’s Mental Health Advisory Group, the Feasibility and Acceptability Support Team for Researchers (FAST-R), and the Service Users and Advisory Group. We thank Carolina Fialho for contributions to trial preparation, study documentation and researcher training; Tanya Ricci for governance and administrative support; and Qixuan Wei for assistance with booklet distribution. OpenAI ChatGPT GPT-Sol 6.1 and Microsoft Copilot assisted with manuscript drafting, restructuring and language editing.

## Author contributions

KAK contributed to study conception, design and funding acquisition; coordinated trial delivery; supervised and undertook recruitment and data collection; led data preparation and analysis; and drafted the manuscript. JE and SS contributed to study conception and methodology. JY was chief investigator and contributed to study conception, funding acquisition, trial oversight and supervision. IC, ZJ, JJ, HM, SAJ and SYW contributed to trial preparation, participant recruitment and data collection. IC, AH, PYCL, MX, SAJ and XZ contributed to recruitment and data entry and assisted with data preparation and analysis. SM provided lived-experience expertise concerning study materials and recruitment approaches. EU helped with posting of the sessions. All authors critically reviewed the manuscript, approved the final version and agreed to be accountable for the work.

## Data availability

Anonymised trial datasets are planned for deposit in the UK Data Archive through ReShare under the protocol’s planned 12-month embargo. [Link to be inserted upon acceptance].

