## Supplementary Materials for "Feasibility, Acceptability and Safety of Cognitive Bias Modification Utilised to Rectify Errors for Depression (CURED): A Double-Blind Randomised Controlled Trial"

### Supplementary Methods

#### S1. Inclusion and Exclusion Criteria

##### Inclusion exclusion

The inclusion criteria were:

1. Having mild depression or above, assessed by:
   a. Scoring $\geq 15$ (mild) on Beck Depression Inventory-II (BDI-II) (Beck et al., 1996) AND
   b. Answering ‘yes’ to either or both of two depression questions (Section A, questions 1 and 2) in the Mini-International Neuropsychiatric Interview Screen (M.I.N.I.; Sheehan et al., 1998).
2. Age 18 years or over.

The exclusion criteria are:

1. Any medical condition that impedes the completion of the study tasks (e.g., advanced cancer, serious heart disease, stroke, dementia);
2. Having received psychological therapy targeting the same cognitive mechanisms as the intervention in the 2 months leading up to participation;
3. If on psychotropic medication, having changed medication or dose within the month prior to participating in the study or expected to do so during the study;
4. Psychosis, according to screening item of the Modified MINI Screen;
5. Substance or alcohol misuse operationalised as $\geq 2$ total score on CAGE questions Adapted to Include Drug Use (CAGE-AID; Brown & Rounds, 1995) ;
6. Self-reported Autism Spectrum Disorder diagnosis

7. A previous head injury resulting in a loss of consciousness;
8. Reporting suicidal thoughts with current intent, as assessed by BDI-II item 9 and follow-up Columbia-Suicide Severity Rating Scale (C-SSRS; Posner et al., 2011) questions 3 and 4, with exclusion if answering "Yes" to question 4;
9. Participating in any other interventional study concurrently.

Starting therapy or changing medication after randomisation did not automatically exclude participants from follow-up.

### S2. Brief Descriptions of Measures Used in the Study

#### *Target Mechanism (Interpretation Bias) Measures*

*Scrambled Sentences Test (SST; Wenzlaff, 1993; Würtz et al., 2022)*

A 12-item cognitive task involving rearrangement of six-word scrambled sentences into grammatically correct statements, while under time pressure.

*Similarity Rating Test (SRT; Yiend et al., 2014)*

A validated measure of interpretation bias in which participants read ten ambiguous scenarios followed by sentences reflecting positive and negative interpretations, rating each for similarity to the original passage.

#### *Clinical Symptom Measures*

*Mini-International Neuropsychiatric Interview (M.I.N.I.; Sheehan et al., 1998) – MDD Module*

A structured diagnostic interview used to determine whether participants meet DSM/ICD criteria for major depressive disorder at baseline.

*Beck Depression Inventory-II (BDI-II;Beck et al., 1996)*

A 21-item self-report questionnaire assessing the severity of depressive symptoms on a 0–3 scale, with higher scores indicating greater depression severity.

*Patient Health Questionnaire-9 (PHQ-9; Kroenke et al., 2001; Zuithoff et al., 2010)*

A 9-item self-report scale measuring depressive symptoms on a 0–3 scale, widely used for tracking symptom severity and change over time.

*Depression, Anxiety, and Stress Scale-21 (DASS-21; Lovibond & Lovibond, 1995)*

A 21-item self-report measure assessing depression, anxiety, and stress, scored on a 0–3 scale to yield three subscale totals.

*Generalised Anxiety Disorder-7 (GAD-7; Spitzer et al., 2006)*

A 7-item self-report questionnaire evaluating anxiety severity on a 0–3 scale, with higher scores reflecting greater anxiety.

#### Exploratory Measures

A set of cognitive content and process measures will be included to examine potential mechanisms of change and generate hypotheses for future work.

##### *Cognitive Content Measures*

*Automatic Thoughts Questionnaire–Revised (ATQ-R; Hollon & Kendall, 1980)*

A 40-item self-report measure of automatic thoughts relevant to depression, comprising 30 negative and 10 positive items rated on a 5-point scale to yield total frequency scores of negative thinking.

*Cognitive Distortions Scale (CDS; Covin et al., 2011)*

A 20-item questionnaire assessing 10 types of cognitive distortions across interpersonal and achievement domains, rated on a 7-point scale indicating how often each distortion occurs.

*Prospective Imagery Task (PIT; Blackwell et al., 2013)*

A 20-item task assessing the vividness of positive and negative future-oriented mental imagery, with higher ratings indicating more vivid prospective imagery.

##### *Cognitive Process Measures*

*Repetitive Thinking Questionnaire (RTQ-10; McEvoy et al., 2014)*

A 10-item self-report scale measuring the tendency to engage in repetitive, transdiagnostic negative thinking following distressing events.

*Interpretation Inflexibility Task (IIT; Deng et al., 2022)*

A picture-based paradigm assessing interpretation bias and flexibility across three progressively clarified social scenarios, with higher scores reflecting greater interpretive flexibility.

##### ***Psychosocial Functioning & Mood Monitoring***

*Recovering Quality of Life (ReQoL-20; Keetharuth et al., 2018)*

A 20-item self-report measure of recovery-oriented quality of life, where higher total scores indicate better well-being and functioning.

*Visual Analogue Scales (VAS) for Mood*

A single-item scales assessing momentary levels of happiness on a 0–100 continuum, with higher scores indicating greater intensity.

*Global Rating of Change (GRC; Kamper et al., 2009)*

A single-item measure of perceived overall change in health status since baseline, indicating whether participants feel worse, the same, or better.

#### S3. Detailed Data Analytic Plan for Secondary Outcomes

Secondary outcomes assessed the suitability of candidate clinical and cognitive measures as potential primary outcomes for a future definitive RCT and provided estimates to inform outcome selection and sample-size planning. Suitability criteria comprised *variability*, assessed through score distributions, variances and floor and ceiling frequencies; and *sensitivity to change*, explored through within-arm changes and between-arm differences over time, with 95% confidence intervals. Outcomes were summarised by randomised allocation and assessment occasion using means, standard deviations, medians, ranges, variances, confidence intervals and levels of missingness.

Within-arm mean changes were calculated among participants with paired baseline and endpoint scores, with t-based 95% confidence intervals. Additional exploratory analyses estimated baseline-adjusted between-arm differences at six and 12 weeks using linear mixed models containing condition/allocation, assessment time (6 or 12 week), their interaction and the corresponding baseline score, with a participant random intercept. Models were fitted using restricted maximum likelihood, with Kenward–Roger small-sample adjustments for contrast confidence intervals. Analyses required a scoreable baseline and at least one observed endpoint. Missing visits were not imputed, and inference assumed missingness was at random conditional on the observed data represented in the models.

Adjusted contrasts (with 95% confidence intervals) were standardised using the baseline SD pooled across the two randomised groups and applied the small-sample Hedges correction, with positive values favouring CURED. Due to software error, data for DASS-21 and IIT could not be retrieved and therefore were omitted from all analyses. Analyses were conducted in R using *lme4* and *emmeans*, and clinical and cognitive estimates were interpreted as exploratory rather than establishing efficacy.

**Figure S1.** An example CURED item

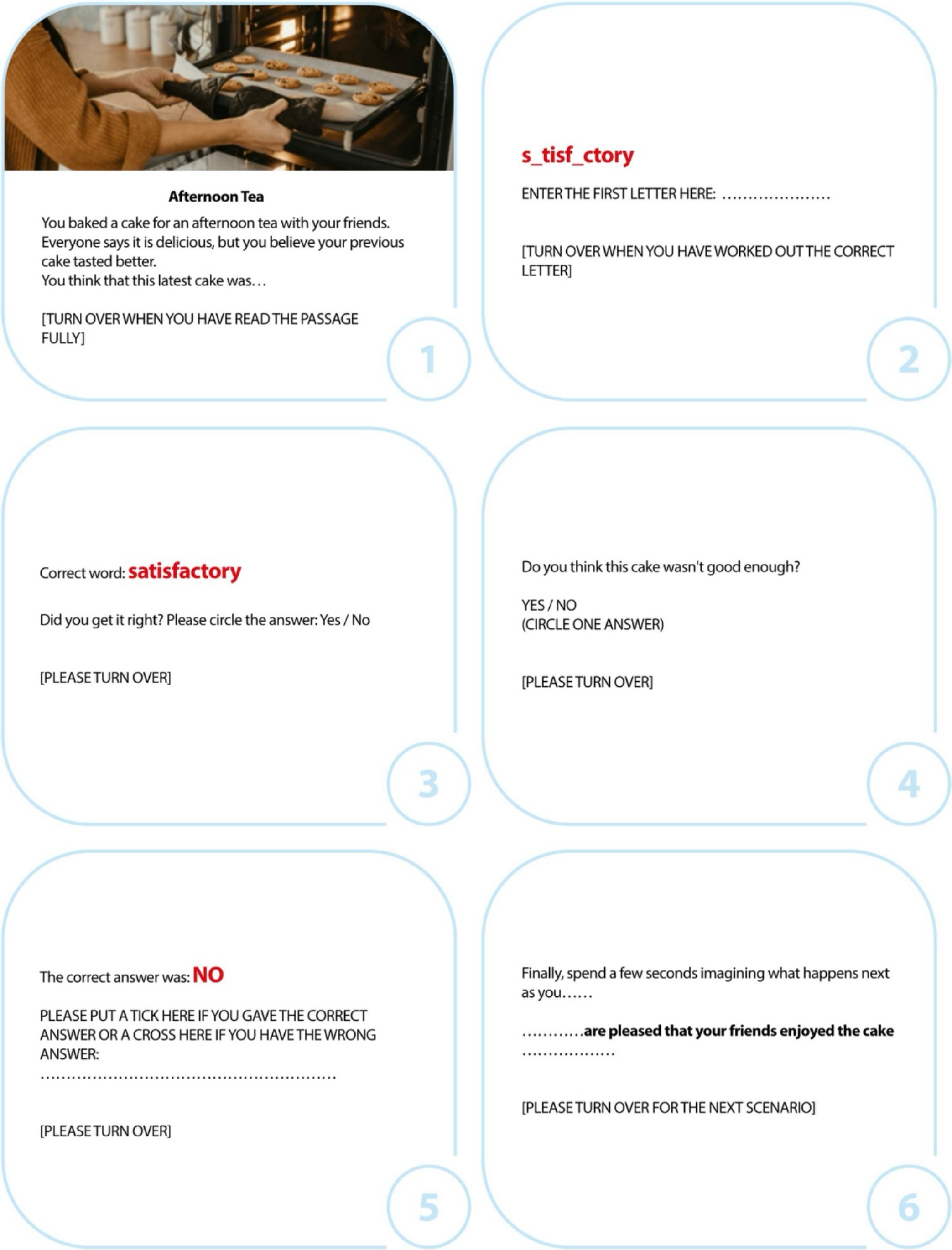


Copyright © 2024, Jenny Yiend, King's College London. All rights reserved.

**Figure S2**. An example control condition item

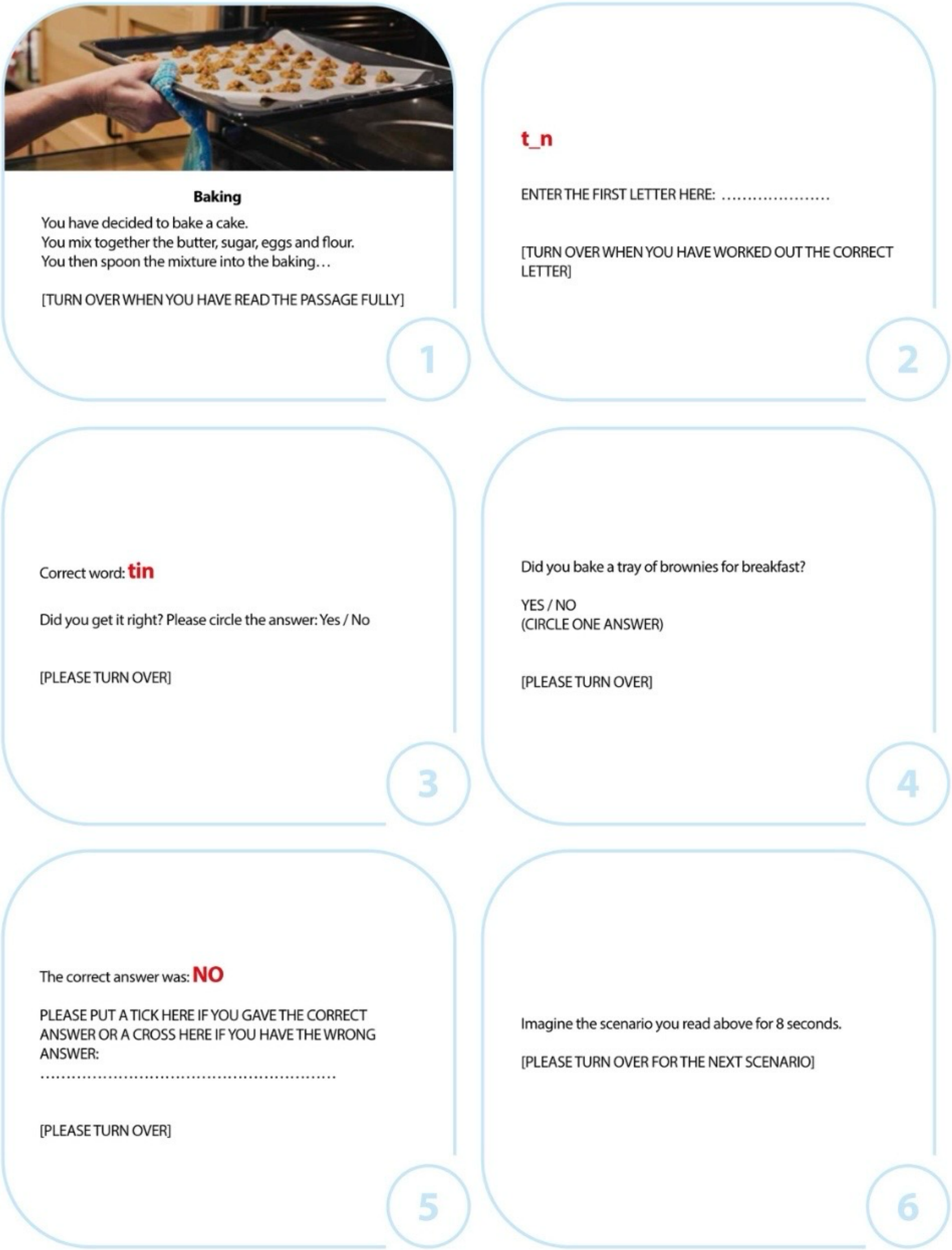


Copyright © 2024, Jenny Yiend, King’s College London. All rights reserved.

**Table S1.** Schedule of Enrolment, Interventions and Assessments

| | **Screening<br>(- $T_1$ to $T_0$)** | **Baseline<br>($T_0$)** | **Interim Assessments<br>($T_{i1-5)}$** | **6- Week Follow-Up Assessment<br>($T_1$)** | **12-Week Follow-Up<br>($T_2$)** |
|---|---|---|---|---|---|
| **ENROLMENT** | | | | | |
| ***Informed Consent Procedures*** | | | | | |
| Participant Information Sheet | X | | | | |
| Consent Form | X | | | | |
| ***Eligibility Check*** | | | | | |
| Inclusion/Exclusion Criteria Checklist | X | | | | |
| Capacity Assessment Tool (if applicable) | X | | | | |
| M.I.N.I. Screening Tool | X | | | | |
| Beck Depression Inventory – II (BDI-II) | X | X | | X | X |
| **INTERVENTION/ COMPARATOR** | | | | | |
| CURED (Intervention) | | ─ | ─ | → | |
| Neutral CBM-I (Control) | | ─ | ─ | → | |

| | | | | | |
|---|---|---|---|---|---|
| **ASSESSMENT INSTRUMENTS** | | | | | |
| ***Sociodemographic Information*** | | | | | |
| Socio-demographic questionnaire | | X | | | |
| ***Clinical Symptoms*** | | | | | |
| M.I.N.I. MDD Module | | X | | | |
| Patient Health Questionnaire-9 (PHQ-9) | | X | X | X | X |
| Beck Depression Inventory-II (BDI-II) | | X | | X | X |
| Depression, Anxiety, and Stress Scale-21 (DASS-21) | | X | | X | X |
| Generalized Anxiety Disorder-7 (GAD-7) | | X | | X | X |
| ***Interpretation Bias*** | | | | | |
| Scrambled Sentence Task (SST) | | X<br>C/bal | X<br>C/bal | X<br>C/bal | X<br>C/bal |
| Similarity Rating Test (SRT) | | X<br>C/bal | | X<br>C/bal | X<br>C/bal |
| ***Cognitive Content*** | | | | | |
| Automatic Thought Questionnaire-Revised (ATQ-R) | | X | | X | X |
| Cognitive Distortions | | X | | X | X |

| | | | | | |
|---|---|---|---|---|---|
| Scale (CDS) | | | | | |
| *Prospective Imagery Task (PIT)* | | X | | X | X |
| ***Cognitive Process*** | | | | | |
| Repetitive Thinking Questionnaire (RTQ-10) | | X | | X | X |
| Interpretation Inflexibility Task (IIT) | | X | | X | |
| ***Psychosocial Functioning & Mood*** | | | | | |
| Recovery of Quality of Life-20 (ReQoL-20) | | X | | X | X |
| Visual Analogue Scale (VAS) for Mood | | | X | | |
| Global rating of change (GRC): 1 item | | | | X | X |
| ***Feasibility Measures*** | | | | | |
| Credibility/Expectancy Questionnaire (CEQ) | | X | | X | |
| Exit Questionnaire | | | | | X |

[a] Arrow indicates continuous delivery of the assigned condition

[b] C/bal stands for counterbalancing, which was used alternate item content across multiple timepoints to prevent order effects. The specific counterbalancing schedule is available upon request.

[c] The interim (i.e., weekly) assessments are completed only after completing the intervention/control session of that week

### Supplementary Results

**Table S2**

*Assessment Record Availability by Randomised Allocation*

| Visit | CURED | Control | Overall |
|---|---|---|---|
| Baseline | 30/30 (100.0%)<br>95% CI [88.6, 100.0] | 29/29 (100.0%)<br>95% CI [88.3, 100.0] | 59/59 (100.0%)<br>95% CI [93.9, 100.0] |
| Week 1 | 29/30 (96.7%)<br>95% CI [83.3, 99.4] | 25/29 (86.2%)<br>95% CI [69.4, 94.5] | 54/59 (91.5%)<br>95% CI [81.6, 96.3] |
| Week 2 | 27/30 (90.0%)<br>95% CI [74.4, 96.5] | 26/29 (89.7%)<br>95% CI [73.6, 96.4] | 53/59 (89.8%)<br>95% CI [79.5, 95.3] |
| Week 3 | 28/30 (93.3%)<br>95% CI [78.7, 98.2] | 26/29 (89.7%)<br>95% CI [73.6, 96.4] | 54/59 (91.5%)<br>95% CI [81.6, 96.3] |
| Week 4 | 27/30 (90.0%)<br>95% CI [74.4, 96.5] | 24/29 (82.8%)<br>95% CI [65.5, 92.4] | 51/59 (86.4%)<br>95% CI [75.5, 93.0] |
| Week 5 | 25/30 (83.3%)<br>95% CI [66.4, 92.7] | 23/29 (79.3%)<br>95% CI [61.6, 90.2] | 48/59 (81.4%)<br>95% CI [69.6, 89.3] |
| 6 weeks | 29/30 (96.7%)<br>95% CI [83.3, 99.4] | 27/29 (93.1%)<br>95% CI [78.0, 98.1] | 56/59 (94.9%)<br>95% CI [86.1, 98.3] |
| 12 weeks | 26/30 (86.7%)<br>95% CI [70.3, 94.7] | 23/29 (79.3%)<br>95% CI [61.6, 90.2] | 49/59 (83.1%)<br>95% CI [71.5, 90.5] |

*Note.* Values are $n/N$ (%), followed by Wilson 95% CIs on the percentage scale. The denominator is all randomised participants. Presence of a matched assessment record is not proof of completion of every questionnaire/task or of the training session itself.

**Table S3**

*Training Session Availability and Adherence by Randomised Allocation*

| Metric | CURED<br>($n = 30$) | Control<br>($n = 29$) | Overall<br>($N = 59$) |
|---|---|---|---|
| Documented sessions, $M$ ($SD$) | 5.20 (1.86) | 4.34 (2.54) | 4.78 (2.24) |
| All 6 sessions, $n$ (%) | 23 (76.7) | 19 (65.5) | 42 (71.2) |
| Protocol threshold: ≥5/6 sessions, $n$ (%) | 26 (86.7) | 20 (69.0) | 46 (78.0) |

*Note.* Values are $M$ ($SD$) or $n$ (%). Means and SDs include all randomised participants, including those with no documented sessions. Percentages use all randomised participants within the relevant group as the denominator.

**Table S4**

*Item Completion and Response Accuracy in Documented Training Sessions*

| **Measure** | **CURED** <br> **($n = 27$)** | **Control** <br> **($n = 24$)** |
| --- | --- | --- |
| Item completion | 99.83 (0.33) | 99.75 (1.02) |
| Correct letters | 99.08 (0.81) | 98.45 (1.87) |
| Correct comprehension answers | 86.90 (11.90) | 92.90 (3.35) |

*Note.* Values are mean percentages (*SD*). For each participant, recorded item-completion or correct-response counts were summed across sessions with positive item-completion counts and divided by 40 multiplied by the number of those sessions. Participant percentages were then summarised within each allocation group. Participants without such session records were excluded from this table. Unavailable-session zero placeholders did not contribute to the denominator. These summaries describe the recorded material among participants with scorable sessions; their denominators differ from those of whole-cohort adherence in Table S3.

#### Table S5

*Baseline Standard Deviations and Variances for Future Trial Planning*

| **Outcome** | **CURED** | | | **Control** | | | **Pooled within arm** | |
|---|---|---|---|---|---|---|---|---|
| | ***n*** | ***SD*** | **Variance** | ***n*** | ***SD*** | **Variance** | ***SD*** | **Variance** |
| BDI-II | 30 | 9.22 | 84.99 | 29 | 10.92 | 119.21 | 10.09 | 101.80 |
| PHQ-9 | 30 | 4.66 | 21.75 | 29 | 4.86 | 23.62 | 4.76 | 22.67 |
| GAD-7 | 30 | 3.91 | 15.27 | 29 | 4.53 | 20.55 | 4.23 | 17.87 |
| SRT positive target | 30 | 0.36 | 0.13 | 28 | 0.39 | 0.15 | 0.38 | 0.14 |
| SRT negative target | 30 | 0.54 | 0.29 | 28 | 0.38 | 0.14 | 0.47 | 0.22 |
| SST positive index | 29 | 0.23 | 0.05 | 28 | 0.20 | 0.04 | 0.22 | 0.05 |
| ATQ-R Negative | 30 | 21.96 | 482.10 | 29 | 26.56 | 705.60 | 24.33 | 591.89 |
| ATQ-R Positive | 30 | 6.86 | 46.99 | 29 | 6.84 | 46.83 | 6.85 | 46.91 |
| CDS Total | 30 | 18.80 | 353.36 | 29 | 19.49 | 379.81 | 19.14 | 366.35 |
| CDS social | 30 | 9.32 | 86.94 | 29 | 10.12 | 102.35 | 9.72 | 94.51 |
| CDS Achievement | 30 | 10.43 | 108.78 | 29 | 10.70 | 114.46 | 10.56 | 111.57 |
| PIT Negative | 30 | 7.87 | 61.96 | 29 | 6.75 | 45.61 | 7.34 | 53.93 |
| PIT Positive | 30 | 7.43 | 55.15 | 29 | 6.19 | 38.36 | 6.85 | 46.91 |
| RTQ-10 | 30 | 9.39 | 88.24 | 29 | 8.63 | 74.40 | 9.02 | 81.44 |
| ReQoL-20 | 30 | 10.46 | 109.50 | 29 | 10.76 | 115.75 | 10.61 | 112.57 |

*Note.* Variances are squared score units. Pooled values are within-arm baseline estimates weighted by $n - 1$, not combined-sample variability including between-arm mean differences; they match the Hedges $g$ standardisers. SRT requires complete target scores; SST requires at least one valid response. A dash indicates an unavailable estimate. PIT uses ten-item totals (10–50). CDS social denotes the interpersonal/social subscale.

**Table S6**

*Observed Descriptive Statistics for All Continuous Candidate Outcomes*

| Outcome | Visit | Arm | $n$ | $M$ | $SD$ | Variance | Median | Range | $M$ [95% CI] |
|---|---|---|---|---|---|---|---|---|---|
| BDI-II | Baseline | CURED | 30 | 31.67 | 9.22 | 84.99 | 32.50 | [15, 47] | [28.22, 35.11] |
| BDI-II | Baseline | Control | 29 | 30.00 | 10.92 | 119.21 | 30.00 | [7, 59] | [25.85, 34.15] |
| BDI-II | 6 weeks | CURED | 29 | 21.31 | 11.78 | 138.86 | 19.00 | [0, 49] | [16.83, 25.79] |
| BDI-II | 6 weeks | Control | 27 | 24.11 | 9.52 | 90.56 | 23.00 | [8, 44] | [20.35, 27.88] |
| BDI-II | 12 weeks | CURED | 26 | 20.58 | 13.79 | 190.09 | 17.50 | [0, 50] | [15.01, 26.15] |
| BDI-II | 12 weeks | Control | 23 | 23.96 | 10.46 | 109.41 | 21.00 | [9, 47] | [19.43, 28.48] |
| PHQ-9 | Baseline | CURED | 30 | 15.67 | 4.66 | 21.75 | 17.00 | [3, 22] | [13.93, 17.41] |
| PHQ-9 | Baseline | Control | 29 | 15.14 | 4.86 | 23.62 | 14.00 | [6, 24] | [13.29, 16.99] |
| PHQ-9 | 6 weeks | CURED | 29 | 9.62 | 5.58 | 31.10 | 9.00 | [1, 22] | [7.50, 11.74] |
| PHQ-9 | 6 weeks | Control | 27 | 10.74 | 5.51 | 30.35 | 11.00 | [3, 23] | [8.56, 12.92] |
| PHQ-9 | 12 weeks | CURED | 26 | 9.73 | 6.26 | 39.24 | 9.50 | [0, 23] | [7.20, 12.26] |
| PHQ-9 | 12 weeks | Control | 23 | 11.22 | 5.50 | 30.27 | 10.00 | [4, 23] | [8.84, 13.60] |
| GAD-7 | Baseline | CURED | 30 | 11.63 | 3.91 | 15.27 | 12.00 | [2, 18] | [10.17, 13.09] |
| GAD-7 | Baseline | Control | 29 | 11.14 | 4.53 | 20.55 | 11.00 | [3, 21] | [9.41, 12.86] |
| GAD-7 | 6 weeks | CURED | 29 | 8.00 | 4.46 | 19.86 | 7.00 | [2, 17] | [6.30, 9.70] |
| GAD-7 | 6 weeks | Control | 27 | 9.19 | 4.40 | 19.39 | 9.00 | [1, 19] | [7.44, 10.93] |
| GAD-7 | 12 weeks | CURED | 26 | 8.38 | 5.25 | 27.61 | 7.00 | [0, 19] | [6.26, 10.51] |
| GAD-7 | 12 weeks | Control | 23 | 8.91 | 3.57 | 12.72 | 8.00 | [3, 21] | [7.37, 10.46] |
| SRT positive target | Baseline | CURED | 30 | 2.36 | 0.36 | 0.13 | 2.35 | [1.60, 3.10] | [2.22, 2.49] |
| SRT positive target | Baseline | Control | 28 | 2.51 | 0.39 | 0.15 | 2.45 | [1.80, 3.40] | [2.35, 2.66] |

| Outcome | Visit | Arm | $n$ | $M$ | $SD$ | Variance | Median | Range | $M$ [95% CI] |
|---|---|---|---|---|---|---|---|---|---|
| SRT positive target | 6 weeks | CURED | 29 | 2.77 | 0.33 | 0.11 | 2.80 | [2.10, 3.80] | [2.64, 2.89] |
| SRT positive target | 6 weeks | Control | 26 | 2.65 | 0.44 | 0.19 | 2.65 | [1.60, 3.40] | [2.47, 2.82] |
| SRT positive target | 12 weeks | CURED | 26 | 2.64 | 0.51 | 0.26 | 2.65 | [1.80, 3.80] | [2.43, 2.84] |
| SRT positive target | 12 weeks | Control | 23 | 2.53 | 0.46 | 0.21 | 2.60 | [1.20, 3.10] | [2.33, 2.73] |
| SRT negative target | Baseline | CURED | 30 | 2.36 | 0.54 | 0.29 | 2.40 | [1.40, 3.60] | [2.16, 2.56] |
| SRT negative target | Baseline | Control | 28 | 2.39 | 0.38 | 0.14 | 2.30 | [1.70, 3.30] | [2.24, 2.53] |
| SRT negative target | 6 weeks | CURED | 29 | 2.01 | 0.32 | 0.10 | 1.90 | [1.50, 3.00] | [1.89, 2.14] |
| SRT negative target | 6 weeks | Control | 26 | 2.28 | 0.51 | 0.26 | 2.15 | [1.50, 3.60] | [2.08, 2.49] |
| SRT negative target | 12 weeks | CURED | 26 | 2.15 | 0.39 | 0.15 | 2.20 | [1.50, 3.10] | [1.99, 2.30] |
| SRT negative target | 12 weeks | Control | 23 | 2.20 | 0.41 | 0.16 | 2.20 | [1.50, 3.40] | [2.03, 2.38] |
| SST positive index | Baseline | CURED | 29 | 0.39 | 0.23 | 0.05 | 0.40 | [0.00, 1.00] | [0.30, 0.48] |
| SST positive index | Baseline | Control | 28 | 0.30 | 0.20 | 0.04 | 0.33 | [0.00, 0.62] | [0.22, 0.38] |
| SST positive index | 6 weeks | CURED | 29 | 0.59 | 0.28 | 0.08 | 0.60 | [0.00, 1.00] | [0.48, 0.69] |
| SST positive index | 6 weeks | Control | 26 | 0.41 | 0.24 | 0.06 | 0.40 | [0.00, 0.86] | [0.31, 0.50] |
| SST positive index | 12 weeks | CURED | 26 | 0.55 | 0.28 | 0.08 | 0.52 | [0.00, 1.00] | [0.44, 0.67] |
| SST positive index | 12 weeks | Control | 21 | 0.44 | 0.26 | 0.07 | 0.42 | [0.00, 1.00] | [0.32, 0.56] |
| ATQ-R Negative | Baseline | CURED | 30 | 88.20 | 21.96 | 482.10 | 86.00 | [48, 142] | [80.00, 96.40] |
| ATQ-R Negative | Baseline | Control | 29 | 90.62 | 26.56 | 705.60 | 85.00 | [43, 146] | [80.52, 100.72] |
| ATQ-R Negative | 6 weeks | CURED | 29 | 70.41 | 27.40 | 750.75 | 62.00 | [38, 137] | [59.99, 80.84] |
| ATQ-R Negative | 6 weeks | Control | 27 | 85.26 | 28.20 | 795.43 | 86.00 | [41, 134] | [74.10, 96.42] |
| ATQ-R Negative | 12 weeks | CURED | 26 | 72.58 | 29.10 | 847.05 | 69.50 | [32, 145] | [60.82, 84.33] |
| ATQ-R Negative | 12 weeks | Control | 23 | 85.00 | 24.34 | 592.27 | 87.00 | [40, 122] | [74.48, 95.52] |
| ATQ-R Positive | Baseline | CURED | 30 | 16.80 | 6.86 | 46.99 | 14.00 | [10, 42] | [14.24, 19.36] |

| Outcome | Visit | Arm | $n$ | $M$ | $SD$ | Variance | Median | Range | $M$ [95% CI] |
|---|---|---|---|---|---|---|---|---|---|
| ATQ-R Positive | Baseline | Control | 29 | 18.48 | 6.84 | 46.83 | 18.00 | [10, 39] | [15.88, 21.09] |
| ATQ-R Positive | 6 weeks | CURED | 29 | 20.03 | 7.92 | 62.75 | 18.00 | [11, 43] | [17.02, 23.05] |
| ATQ-R Positive | 6 weeks | Control | 27 | 20.81 | 6.34 | 40.16 | 20.00 | [10, 33] | [18.31, 23.32] |
| ATQ-R Positive | 12 weeks | CURED | 26 | 24.23 | 9.77 | 95.54 | 22.50 | [11, 47] | [20.28, 28.18] |
| ATQ-R Positive | 12 weeks | Control | 23 | 22.48 | 7.86 | 61.72 | 21.00 | [10, 35] | [19.08, 25.88] |
| CDS Total | Baseline | CURED | 30 | 106.87 | 18.80 | 353.36 | 108.00 | [70, 136] | [99.85, 113.89] |
| CDS Total | Baseline | Control | 29 | 96.66 | 19.49 | 379.81 | 96.00 | [56, 140] | [89.24, 104.07] |
| CDS Total | 6 weeks | CURED | 29 | 83.10 | 19.67 | 386.95 | 81.00 | [37, 126] | [75.62, 90.59] |
| CDS Total | 6 weeks | Control | 27 | 93.44 | 20.08 | 403.33 | 93.00 | [54, 132] | [85.50, 101.39] |
| CDS Total | 12 weeks | CURED | 26 | 89.04 | 19.41 | 376.92 | 85.50 | [54, 129] | [81.20, 96.88] |
| CDS Total | 12 weeks | Control | 23 | 89.04 | 20.83 | 433.77 | 90.00 | [50, 140] | [80.04, 98.05] |
| CDS social | Baseline | CURED | 30 | 52.77 | 9.32 | 86.94 | 53.00 | [34, 69] | [49.28, 56.25] |
| CDS social | Baseline | Control | 29 | 48.28 | 10.12 | 102.35 | 47.00 | [30, 70] | [44.43, 52.12] |
| CDS social | 6 weeks | CURED | 29 | 40.76 | 10.74 | 115.33 | 39.00 | [18, 65] | [36.67, 44.84] |
| CDS social | 6 weeks | Control | 27 | 44.81 | 10.85 | 117.70 | 45.00 | [27, 66] | [40.52, 49.11] |
| CDS social | 12 weeks | CURED | 26 | 42.88 | 11.01 | 121.31 | 42.50 | [29, 65] | [38.44, 47.33] |
| CDS social | 12 weeks | Control | 23 | 44.96 | 10.65 | 113.41 | 48.00 | [23, 70] | [40.35, 49.56] |
| CDS Achievement | Baseline | CURED | 30 | 54.10 | 10.43 | 108.78 | 54.00 | [35, 70] | [50.21, 57.99] |
| CDS Achievement | Baseline | Control | 29 | 48.38 | 10.70 | 114.46 | 49.00 | [26, 70] | [44.31, 52.45] |
| CDS Achievement | 6 weeks | CURED | 29 | 42.34 | 10.11 | 102.31 | 42.00 | [19, 61] | [38.50, 46.19] |
| CDS Achievement | 6 weeks | Control | 27 | 48.63 | 11.00 | 121.09 | 47.00 | [27, 66] | [44.28, 52.98] |
| CDS Achievement | 12 weeks | CURED | 26 | 46.15 | 10.59 | 112.14 | 45.50 | [25, 67] | [41.88, 50.43] |
| CDS Achievement | 12 weeks | Control | 23 | 44.09 | 11.10 | 123.26 | 43.00 | [26, 70] | [39.29, 48.89] |

| Outcome | Visit | Arm | $n$ | $M$ | $SD$ | Variance | Median | Range | $M$ [95% CI] |
|---|---|---|---|---|---|---|---|---|---|
| PIT Negative | Baseline | CURED | 30 | 36.90 | 7.87 | 61.96 | 38.50 | [21, 49] | [33.96, 39.84] |
| PIT Negative | Baseline | Control | 29 | 36.55 | 6.75 | 45.61 | 37.00 | [21, 50] | [33.98, 39.12] |
| PIT Negative | 6 weeks | CURED | 29 | 31.76 | 8.25 | 68.12 | 32.00 | [12, 46] | [28.62, 34.90] |
| PIT Negative | 6 weeks | Control | 27 | 34.44 | 7.68 | 59.03 | 34.00 | [16, 46] | [31.41, 37.48] |
| PIT Negative | 12 weeks | CURED | 26 | 30.77 | 8.24 | 67.94 | 30.50 | [16, 46] | [27.44, 34.10] |
| PIT Negative | 12 weeks | Control | 23 | 32.48 | 9.01 | 81.17 | 32.00 | [16, 49] | [28.58, 36.37] |
| PIT Positive | Baseline | CURED | 30 | 27.47 | 7.43 | 55.15 | 28.00 | [15, 50] | [24.69, 30.24] |
| PIT Positive | Baseline | Control | 29 | 25.31 | 6.19 | 38.36 | 26.00 | [10, 40] | [22.95, 27.67] |
| PIT Positive | 6 weeks | CURED | 29 | 29.69 | 8.04 | 64.65 | 30.00 | [10, 50] | [26.63, 32.75] |
| PIT Positive | 6 weeks | Control | 27 | 27.59 | 6.90 | 47.64 | 27.00 | [16, 49] | [24.86, 30.32] |
| PIT Positive | 12 weeks | CURED | 26 | 29.58 | 8.41 | 70.73 | 30.50 | [12, 44] | [26.18, 32.97] |
| PIT Positive | 12 weeks | Control | 23 | 27.22 | 8.06 | 64.91 | 27.00 | [14, 48] | [23.73, 30.70] |
| RTQ-10 | Baseline | CURED | 30 | 37.63 | 9.39 | 88.24 | 39.50 | [16, 50] | [34.13, 41.14] |
| RTQ-10 | Baseline | Control | 29 | 39.55 | 8.63 | 74.40 | 42.00 | [17, 50] | [36.27, 42.83] |
| RTQ-10 | 6 weeks | CURED | 29 | 34.69 | 8.50 | 72.22 | 34.00 | [16, 50] | [31.46, 37.92] |
| RTQ-10 | 6 weeks | Control | 27 | 37.19 | 9.71 | 94.23 | 39.00 | [13, 50] | [33.35, 41.03] |
| RTQ-10 | 12 weeks | CURED | 26 | 30.73 | 9.53 | 90.76 | 29.00 | [12, 50] | [26.88, 34.58] |
| RTQ-10 | 12 weeks | Control | 23 | 36.70 | 8.80 | 77.49 | 36.00 | [18, 50] | [32.89, 40.50] |
| ReQoL-20 | Baseline | CURED | 30 | 27.13 | 10.46 | 109.50 | 25.50 | [6, 53] | [23.23, 31.04] |
| ReQoL-20 | Baseline | Control | 29 | 29.41 | 10.76 | 115.75 | 29.00 | [9, 60] | [25.32, 33.51] |
| ReQoL-20 | 6 weeks | CURED | 29 | 37.76 | 15.11 | 228.26 | 37.00 | [8, 67] | [32.01, 43.51] |
| ReQoL-20 | 6 weeks | Control | 27 | 32.78 | 12.31 | 151.56 | 31.00 | [10, 56] | [27.91, 37.65] |
| ReQoL-20 | 12 weeks | CURED | 26 | 38.27 | 16.17 | 261.40 | 38.00 | [3, 67] | [31.74, 44.80] |

| Outcome | Visit | Arm | $n$ | $M$ | $SD$ | Variance | Median | Range | $M$<br>[95% CI] |
|---|---|---|---|---|---|---|---|---|---|
| ReQoL-20 | 12 weeks | Control | 23 | 35.00 | 11.74 | 137.82 | 32.00 | [13, 61] | [29.92, 40.08] |

*Note.* All summaries are observed available-case estimates; CI columns describe the mean, not the *SD* or variance. Range is [minimum, maximum]. No missing visits are imputed. Most totals and SRT scores require complete items; ReQoL-20 permits mean substitution for up to two missing items. ATQ-R positive totals are direct positive-frequency scores (10–50), higher is more positive; PIT uses ten-item totals. GAD-7 baseline is present in the data/registry but absent from the published timetable.

#### Table S7

*Outcome Scoreability Missingness and Floor and Ceiling Frequencies*

| Outcome | Visit | Arm | Scored $n/N$ | Missing $n$ (%) | At floor $n$ (%) | At ceiling $n$ (%) |
|---|---|---|---|---|---|---|
| BDI-II | Baseline | CURED | 30/30 | 0 (0.0%) | 0 (0.0%) | 0 (0.0%) |
| BDI-II | Baseline | Control | 29/29 | 0 (0.0%) | 0 (0.0%) | 0 (0.0%) |
| BDI-II | 6 weeks | CURED | 29/30 | 1 (3.3%) | 1 (3.4%) | 0 (0.0%) |
| BDI-II | 6 weeks | Control | 27/29 | 2 (6.9%) | 0 (0.0%) | 0 (0.0%) |
| BDI-II | 12 weeks | CURED | 26/30 | 4 (13.3%) | 1 (3.8%) | 0 (0.0%) |
| BDI-II | 12 weeks | Control | 23/29 | 6 (20.7%) | 0 (0.0%) | 0 (0.0%) |
| PHQ-9 | Baseline | CURED | 30/30 | 0 (0.0%) | 0 (0.0%) | 0 (0.0%) |
| PHQ-9 | Baseline | Control | 29/29 | 0 (0.0%) | 0 (0.0%) | 0 (0.0%) |
| PHQ-9 | 6 weeks | CURED | 29/30 | 1 (3.3%) | 0 (0.0%) | 0 (0.0%) |
| PHQ-9 | 6 weeks | Control | 27/29 | 2 (6.9%) | 0 (0.0%) | 0 (0.0%) |
| PHQ-9 | 12 weeks | CURED | 26/30 | 4 (13.3%) | 1 (3.8%) | 0 (0.0%) |
| PHQ-9 | 12 weeks | Control | 23/29 | 6 (20.7%) | 0 (0.0%) | 0 (0.0%) |
| GAD-7 | Baseline | CURED | 30/30 | 0 (0.0%) | 0 (0.0%) | 0 (0.0%) |
| GAD-7 | Baseline | Control | 29/29 | 0 (0.0%) | 0 (0.0%) | 1 (3.4%) |
| GAD-7 | 6 weeks | CURED | 29/30 | 1 (3.3%) | 0 (0.0%) | 0 (0.0%) |
| GAD-7 | 6 weeks | Control | 27/29 | 2 (6.9%) | 0 (0.0%) | 0 (0.0%) |
| GAD-7 | 12 weeks | CURED | 26/30 | 4 (13.3%) | 1 (3.8%) | 0 (0.0%) |
| GAD-7 | 12 weeks | Control | 23/29 | 6 (20.7%) | 0 (0.0%) | 1 (4.3%) |
| SRT positive target | Baseline | CURED | 30/30 | 0 (0.0%) | 0 (0.0%) | 0 (0.0%) |
| SRT positive target | Baseline | Control | 28/29 | 1 (3.4%) | 0 (0.0%) | 0 (0.0%) |
| SRT positive target | 6 weeks | CURED | 29/30 | 1 (3.3%) | 0 (0.0%) | 0 (0.0%) |
| SRT positive target | 6 weeks | Control | 26/29 | 3 (10.3%) | 0 (0.0%) | 0 (0.0%) |
| SRT positive target | 12 weeks | CURED | 26/30 | 4 (13.3%) | 0 (0.0%) | 0 (0.0%) |
| SRT positive target | 12 weeks | Control | 23/29 | 6 (20.7%) | 0 (0.0%) | 0 (0.0%) |
| SRT negative target | Baseline | CURED | 30/30 | 0 (0.0%) | 0 (0.0%) | 0 (0.0%) |
| SRT negative target | Baseline | Control | 28/29 | 1 (3.4%) | 0 (0.0%) | 0 (0.0%) |
| SRT negative target | 6 weeks | CURED | 29/30 | 1 (3.3%) | 0 (0.0%) | 0 (0.0%) |
| SRT negative target | 6 weeks | Control | 26/29 | 3 (10.3%) | 0 (0.0%) | 0 (0.0%) |
| SRT negative target | 12 weeks | CURED | 26/30 | 4 (13.3%) | 0 (0.0%) | 0 (0.0%) |

| Outcome | Visit | Arm | Scored *n*/*N* | Missing *n* (%) | At floor *n* (%) | At ceiling *n* (%) |
|---|---|---|---|---|---|---|
| SRT negative target | 12 weeks | Control | 23/29 | 6 (20.7%) | 0 (0.0%) | 0 (0.0%) |
| SST positive index | Baseline | CURED | 29/30 | 1 (3.3%) | 4 (13.8%) | 1 (3.4%) |
| SST positive index | Baseline | Control | 28/29 | 1 (3.4%) | 5 (17.9%) | 0 (0.0%) |
| SST positive index | 6 weeks | CURED | 29/30 | 1 (3.3%) | 1 (3.4%) | 4 (13.8%) |
| SST positive index | 6 weeks | Control | 26/29 | 3 (10.3%) | 1 (3.8%) | 0 (0.0%) |
| SST positive index | 12 weeks | CURED | 26/30 | 4 (13.3%) | 1 (3.8%) | 3 (11.5%) |
| SST positive index | 12 weeks | Control | 21/29 | 8 (27.6%) | 2 (9.5%) | 1 (4.8%) |
| ATQ-R Negative | Baseline | CURED | 30/30 | 0 (0.0%) | 0 (0.0%) | 0 (0.0%) |
| ATQ-R Negative | Baseline | Control | 29/29 | 0 (0.0%) | 0 (0.0%) | 0 (0.0%) |
| ATQ-R Negative | 6 weeks | CURED | 29/30 | 1 (3.3%) | 0 (0.0%) | 0 (0.0%) |
| ATQ-R Negative | 6 weeks | Control | 27/29 | 2 (6.9%) | 0 (0.0%) | 0 (0.0%) |
| ATQ-R Negative | 12 weeks | CURED | 26/30 | 4 (13.3%) | 0 (0.0%) | 0 (0.0%) |
| ATQ-R Negative | 12 weeks | Control | 23/29 | 6 (20.7%) | 0 (0.0%) | 0 (0.0%) |
| ATQ-R Positive | Baseline | CURED | 30/30 | 0 (0.0%) | 2 (6.7%) | 0 (0.0%) |
| ATQ-R Positive | Baseline | Control | 29/29 | 0 (0.0%) | 2 (6.9%) | 0 (0.0%) |
| ATQ-R Positive | 6 weeks | CURED | 29/30 | 1 (3.3%) | 0 (0.0%) | 0 (0.0%) |
| ATQ-R Positive | 6 weeks | Control | 27/29 | 2 (6.9%) | 2 (7.4%) | 0 (0.0%) |
| ATQ-R Positive | 12 weeks | CURED | 26/30 | 4 (13.3%) | 0 (0.0%) | 0 (0.0%) |
| ATQ-R Positive | 12 weeks | Control | 23/29 | 6 (20.7%) | 2 (8.7%) | 0 (0.0%) |
| CDS Total | Baseline | CURED | 30/30 | 0 (0.0%) | 0 (0.0%) | 0 (0.0%) |
| CDS Total | Baseline | Control | 29/29 | 0 (0.0%) | 0 (0.0%) | 1 (3.4%) |
| CDS Total | 6 weeks | CURED | 29/30 | 1 (3.3%) | 0 (0.0%) | 0 (0.0%) |
| CDS Total | 6 weeks | Control | 27/29 | 2 (6.9%) | 0 (0.0%) | 0 (0.0%) |
| CDS Total | 12 weeks | CURED | 26/30 | 4 (13.3%) | 0 (0.0%) | 0 (0.0%) |
| CDS Total | 12 weeks | Control | 23/29 | 6 (20.7%) | 0 (0.0%) | 1 (4.3%) |
| CDS social | Baseline | CURED | 30/30 | 0 (0.0%) | 0 (0.0%) | 0 (0.0%) |
| CDS social | Baseline | Control | 29/29 | 0 (0.0%) | 0 (0.0%) | 1 (3.4%) |
| CDS social | 6 weeks | CURED | 29/30 | 1 (3.3%) | 0 (0.0%) | 0 (0.0%) |
| CDS social | 6 weeks | Control | 27/29 | 2 (6.9%) | 0 (0.0%) | 0 (0.0%) |
| CDS social | 12 weeks | CURED | 26/30 | 4 (13.3%) | 0 (0.0%) | 0 (0.0%) |
| CDS social | 12 weeks | Control | 23/29 | 6 (20.7%) | 0 (0.0%) | 1 (4.3%) |
| CDS Achievement | Baseline | CURED | 30/30 | 0 (0.0%) | 0 (0.0%) | 1 (3.3%) |
| CDS Achievement | Baseline | Control | 29/29 | 0 (0.0%) | 0 (0.0%) | 1 (3.4%) |

| Outcome | Visit | Arm | Scored $n/N$ | Missing $n$ (%) | At floor $n$ (%) | At ceiling $n$ (%) |
|---|---|---|---|---|---|---|
| CDS Achievement | 6 weeks | CURED | 29/30 | 1 (3.3%) | 0 (0.0%) | 0 (0.0%) |
| CDS Achievement | 6 weeks | Control | 27/29 | 2 (6.9%) | 0 (0.0%) | 0 (0.0%) |
| CDS Achievement | 12 weeks | CURED | 26/30 | 4 (13.3%) | 0 (0.0%) | 0 (0.0%) |
| CDS Achievement | 12 weeks | Control | 23/29 | 6 (20.7%) | 0 (0.0%) | 1 (4.3%) |
| PIT Negative | Baseline | CURED | 30/30 | 0 (0.0%) | 0 (0.0%) | 0 (0.0%) |
| PIT Negative | Baseline | Control | 29/29 | 0 (0.0%) | 0 (0.0%) | 1 (3.4%) |
| PIT Negative | 6 weeks | CURED | 29/30 | 1 (3.3%) | 0 (0.0%) | 0 (0.0%) |
| PIT Negative | 6 weeks | Control | 27/29 | 2 (6.9%) | 0 (0.0%) | 0 (0.0%) |
| PIT Negative | 12 weeks | CURED | 26/30 | 4 (13.3%) | 0 (0.0%) | 0 (0.0%) |
| PIT Negative | 12 weeks | Control | 23/29 | 6 (20.7%) | 0 (0.0%) | 0 (0.0%) |
| PIT Positive | Baseline | CURED | 30/30 | 0 (0.0%) | 0 (0.0%) | 1 (3.3%) |
| PIT Positive | Baseline | Control | 29/29 | 0 (0.0%) | 1 (3.4%) | 0 (0.0%) |
| PIT Positive | 6 weeks | CURED | 29/30 | 1 (3.3%) | 1 (3.4%) | 1 (3.4%) |
| PIT Positive | 6 weeks | Control | 27/29 | 2 (6.9%) | 0 (0.0%) | 0 (0.0%) |
| PIT Positive | 12 weeks | CURED | 26/30 | 4 (13.3%) | 0 (0.0%) | 0 (0.0%) |
| PIT Positive | 12 weeks | Control | 23/29 | 6 (20.7%) | 0 (0.0%) | 0 (0.0%) |
| RTQ-10 | Baseline | CURED | 30/30 | 0 (0.0%) | 0 (0.0%) | 2 (6.7%) |
| RTQ-10 | Baseline | Control | 29/29 | 0 (0.0%) | 0 (0.0%) | 4 (13.8%) |
| RTQ-10 | 6 weeks | CURED | 29/30 | 1 (3.3%) | 0 (0.0%) | 2 (6.9%) |
| RTQ-10 | 6 weeks | Control | 27/29 | 2 (6.9%) | 0 (0.0%) | 1 (3.7%) |
| RTQ-10 | 12 weeks | CURED | 26/30 | 4 (13.3%) | 0 (0.0%) | 1 (3.8%) |
| RTQ-10 | 12 weeks | Control | 23/29 | 6 (20.7%) | 0 (0.0%) | 2 (8.7%) |
| ReQoL-20 | Baseline | CURED | 30/30 | 0 (0.0%) | 0 (0.0%) | 0 (0.0%) |
| ReQoL-20 | Baseline | Control | 29/29 | 0 (0.0%) | 0 (0.0%) | 0 (0.0%) |
| ReQoL-20 | 6 weeks | CURED | 29/30 | 1 (3.3%) | 0 (0.0%) | 0 (0.0%) |
| ReQoL-20 | 6 weeks | Control | 27/29 | 2 (6.9%) | 0 (0.0%) | 0 (0.0%) |
| ReQoL-20 | 12 weeks | CURED | 26/30 | 4 (13.3%) | 0 (0.0%) | 0 (0.0%) |
| ReQoL-20 | 12 weeks | Control | 23/29 | 6 (20.7%) | 0 (0.0%) | 0 (0.0%) |

*Note.* Unscoreable counts use the full randomised denominator within arm (CURED 30; control 29), including unavailable visits and item-scoreability failures. Floor/ceiling percentages use observed scores only and theoretical scale endpoints. Structural DASS absence is distinct from participant non-response. A dash in a floor/ceiling cell means no scores were available, not zero floor/ceiling observations.

**Table S8**

*Exploratory Baseline Adjusted Differences and Standardised Effects*

| Outcome | Visit | Model | Unique $n$ | Visit $n$ | Baseline pooled $SD$ | CURED − control MD [95% CI] | Hedges’ $g$ [95% CI] |
|---|---|---|---|---|---|---|---|
| BDI-II | 6 weeks | Mixed model | 56 | 56 | 10.09 | −3.27 [−8.51, 1.97] | 0.32 [−0.19, 0.83] |
| BDI-II | 12 weeks | Mixed model | 56 | 49 | 10.09 | −4.00 [−9.40, 1.40] | 0.39 [−0.14, 0.92] |
| PHQ-9 | 6 weeks | Mixed model | 56 | 56 | 4.76 | −1.09 [−3.92, 1.75] | 0.23 [−0.36, 0.81] |
| PHQ-9 | 12 weeks | Mixed model | 56 | 49 | 4.76 | −1.40 [−4.33, 1.52] | 0.29 [−0.32, 0.90] |
| GAD-7 | 6 weeks | Mixed model | 56 | 56 | 4.23 | −1.35 [−3.45, 0.76] | 0.31 [−0.18, 0.81] |
| GAD-7 | 12 weeks | Mixed model | 56 | 49 | 4.23 | −1.06 [−3.23, 1.11] | 0.25 [−0.26, 0.75] |
| SRT positive target | 6 weeks | Mixed model | 55 | 54 | 0.38 | 0.18 [−0.05, 0.40] | 0.46 [−0.12, 1.04] |
| SRT positive target | 12 weeks | Mixed model | 55 | 48 | 0.38 | 0.22 [−0.02, 0.45] | 0.56 [−0.04, 1.17] |
| SRT negative target | 6 weeks | Mixed model | 55 | 54 | 0.47 | −0.26 [−0.47, −0.05] | 0.55 [0.11, 0.99] |
| SRT negative target | 12 weeks | Mixed model | 55 | 48 | 0.47 | −0.04 [−0.26, 0.18] | 0.08 [−0.39, 0.54] |
| SST positive index | 6 weeks | Mixed model | 53 | 53 | 0.22 | 0.13 [−0.01, 0.28] | 0.61 [−0.03, 1.26] |
| SST positive index | 12 weeks | Mixed model | 53 | 45 | 0.22 | 0.04 [−0.11, 0.19] | 0.18 [−0.50, 0.86] |

| Outcome | Visit | Model | Unique $n$ | Visit $n$ | Baseline pooled $SD$ | CURED − control MD [95% CI] | Hedges’ $g$ [95% CI] |
|---|---|---|---|---|---|---|---|
| ATQ-R Negative | 6 weeks | Mixed model | 56 | 56 | 24.33 | −11.84 [−23.65, −0.02] | 0.48 [0.00, 0.96] |
| ATQ-R Negative | 12 weeks | Mixed model | 56 | 49 | 24.33 | −10.19 [−22.46, 2.07] | 0.41 [−0.08, 0.91] |
| ATQ-R Positive | 6 weeks | Mixed model | 56 | 56 | 6.85 | −0.47 [−4.15, 3.21] | −0.07 [−0.60, 0.46] |
| ATQ-R Positive | 12 weeks | Mixed model | 56 | 49 | 6.85 | 1.45 [−2.36, 5.26] | 0.21 [−0.34, 0.76] |
| CDS Total | 6 weeks | Mixed model | 56 | 56 | 19.14 | −17.11 [−25.71, −8.51] | 0.88 [0.44, 1.33] |
| CDS Total | 12 weeks | Mixed model | 56 | 49 | 19.14 | −8.81 [−17.78, 0.16] | 0.45 [−0.01, 0.92] |
| CDS social | 6 weeks | Mixed model | 56 | 56 | 9.72 | −6.76 [−11.62, −1.90] | 0.69 [0.19, 1.18] |
| CDS social | 12 weeks | Mixed model | 56 | 49 | 9.72 | −5.61 [−10.69, −0.53] | 0.57 [0.05, 1.08] |
| CDS Achievement | 6 weeks | Mixed model | 56 | 56 | 10.56 | −10.14 [−14.68, −5.61] | 0.95 [0.52, 1.37] |
| CDS Achievement | 12 weeks | Mixed model | 56 | 49 | 10.56 | −2.93 [−7.69, 1.84] | 0.27 [−0.17, 0.72] |
| PIT Negative | 6 weeks | Mixed model | 56 | 56 | 7.34 | −2.23 [−5.73, 1.27] | 0.30 [−0.17, 0.77] |
| PIT Negative | 12 weeks | Mixed model | 56 | 49 | 7.34 | −2.08 [−5.75, 1.58] | 0.28 [−0.21, 0.77] |
| PIT Positive | 6 weeks | Mixed model | 56 | 56 | 6.85 | 1.16 [−2.81, 5.12] | 0.17 [−0.40, 0.74] |
| PIT Positive | 12 weeks | Mixed model | 56 | 49 | 6.85 | 1.73 [−2.35, 5.81] | 0.25 [−0.34, 0.84] |

| Outcome | Visit | Model | Unique $n$ | Visit $n$ | Baseline pooled *SD* | CURED − control MD [95% CI] | Hedges’ $g$ [95% CI] |
|---|---|---|---|---|---|---|---|
| RTQ-10 | 6 weeks | Mixed model | 56 | 56 | 9.02 | −0.60 [−4.40, 3.20] | 0.07 [−0.35, 0.48] |
| RTQ-10 | 12 weeks | Mixed model | 56 | 49 | 9.02 | −4.21 [−8.24, −0.19] | 0.46 [0.02, 0.90] |
| ReQoL-20 | 6 weeks | Mixed model | 56 | 56 | 10.61 | 5.62 [−0.56, 11.80] | 0.52 [−0.05, 1.10] |
| ReQoL-20 | 12 weeks | Mixed model | 56 | 49 | 10.61 | 4.47 [−2.00, 10.94] | 0.42 [−0.19, 1.02] |

*Note.* MD = adjusted mean difference on the original scale; $g$ is direction-aligned so positive values indicate the specified favourable direction for CURED. These post-protocol estimates are not confirmatory tests. Mixed models use baseline as a covariate, allocation × categorical endpoint, a participant random intercept, REML and Kenward–Roger contrasts. Unique model $n$ is the number of participants across endpoints, whereas endpoint $n$ is the number of observations at that occasion. Model $n$ can be lower than descriptive $n$ if baseline scores are unavailable. $g$ CIs rescale MD intervals with the Hedges correction and treat baseline *SD* as fixed. Lower negative-PIT vividness is only an analysis direction code, not established clinical benefit.

#### Table S9

*Complete Pair Changes and Unadjusted Between Arm Differences*

| Outcome | Visit | CURED | | Control | | Difference in change [95% CI] | Endpoint difference [95% CI] |
|---|---|---|---|---|---|---|---|
| | | **Pairs *n*** | **Change [95% CI]** | **Pairs *n*** | **Change [95% CI]** | | |
| BDI-II | 6 weeks | 29 | −10.17 [−13.33, −7.01] | 27 | −6.59 [−10.81, −2.38] | −3.58 [−8.74, 1.58] | −2.80 [−8.52, 2.92] |
| BDI-II | 12 weeks | 26 | −10.85 [−15.23, −6.46] | 23 | −7.00 [−12.48, −1.52] | −3.85 [−10.68, 2.99] | −3.38 [−10.37, 3.61] |
| PHQ-9 | 6 weeks | 29 | −5.83 [−7.67, −3.99] | 27 | −4.78 [−7.07, −2.49] | −1.05 [−3.93, 1.83] | −1.12 [−4.09, 1.85] |
| PHQ-9 | 12 weeks | 26 | −5.42 [−7.90, −2.95] | 23 | −4.09 [−6.89, −1.29] | −1.34 [−4.98, 2.30] | −1.49 [−4.87, 1.89] |
| GAD-7 | 6 weeks | 29 | −3.59 [−5.17, −2.00] | 27 | −2.11 [−3.70, −0.52] | −1.48 [−3.67, 0.72] | −1.19 [−3.56, 1.19] |
| GAD-7 | 12 weeks | 26 | −3.58 [−5.47, −1.69] | 23 | −2.26 [−4.25, −0.27] | −1.32 [−3.98, 1.35] | −0.53 [−3.09, 2.03] |
| SRT positive target | 6 weeks | 29 | 0.40 [0.25, 0.55] | 25 | 0.15 [−0.04, 0.34] | 0.25 [0.01, 0.49] | 0.12 [−0.09, 0.33] |
| SRT positive target | 12 weeks | 26 | 0.29 [0.12, 0.47] | 22 | 0.00 [−0.23, 0.23] | 0.29 [0.01, 0.58] | 0.11 [−0.17, 0.39] |
| SRT negative target | 6 weeks | 29 | −0.35 [−0.56, −0.15] | 25 | −0.14 [−0.34, 0.06] | −0.21 [−0.49, 0.07] | −0.27 [−0.51, −0.04] |
| SRT negative target | 12 weeks | 26 | −0.23 [−0.43, −0.03] | 22 | −0.22 [−0.44, −0.00] | −0.01 [−0.30, 0.28] | −0.06 [−0.29, 0.17] |
| SST positive index | 6 weeks | 28 | 0.19 [0.08, 0.31] | 25 | 0.12 [0.03, 0.21] | 0.07 [−0.07, 0.21] | 0.18 [0.04, 0.32] |
| SST positive index | 12 weeks | 25 | 0.13 [−0.01, 0.27] | 20 | 0.19 [0.09, 0.30] | −0.06 [−0.23, 0.10] | 0.11 [−0.05, 0.27] |
| ATQ-R Negative | 6 weeks | 29 | −16.76 [−25.39, −8.12] | 27 | −6.30 [−14.31, 1.71] | −10.46 [−21.97, 1.05] | −14.85 [−29.76, 0.07] |
| ATQ-R Negative | 12 weeks | 26 | −14.54 [−24.55, −4.53] | 23 | −6.39 [−16.78, 4.00] | −8.15 [−22.19, 5.90] | −12.42 [−27.79, 2.94] |
| ATQ-R Positive | 6 weeks | 29 | 3.07 [−0.12, 6.26] | 27 | 3.37 [1.02, 5.72] | −0.30 [−4.18, 3.58] | −0.78 [−4.61, 3.05] |
| ATQ-R Positive | 12 weeks | 26 | 6.73 [3.63, 9.83] | 23 | 4.70 [1.85, 7.54] | 2.04 [−2.06, 6.14] | 1.75 [−3.32, 6.83] |
| CDS Total | 6 weeks | 29 | −24.79 [−31.08, −18.51] | 27 | −4.74 [−10.49, 1.00] | −20.05 [−28.37, −11.73] | −10.34 [−21.01, 0.32] |
| CDS Total | 12 weeks | 26 | −19.46 [−26.67, −12.26] | 23 | −8.13 [−15.41, −0.85] | −11.33 [−21.30, −1.36] | −0.01 [−11.64, 11.63] |
| CDS social | 6 weeks | 29 | −12.38 [−16.06, −8.70] | 27 | −4.19 [−7.32, −1.05] | −8.19 [−12.92, −3.47] | −4.06 [−9.85, 1.73] |

| Outcome | Visit | CURED | | Control | | Difference in change [95% CI] | Endpoint difference [95% CI] |
| --- | --- | --- | --- | --- | --- | --- | --- |
| | | **Pairs *n*** | **Change [95% CI]** | **Pairs *n*** | **Change [95% CI]** | | |
| CDS social | 12 weeks | 26 | −10.46 [−14.61, −6.31] | 23 | −3.83 [−8.20, 0.55] | −6.64 [−12.50, −0.77] | −2.07 [−8.31, 4.16] |
| CDS Achievement | 6 weeks | 29 | −12.41 [−15.61, −9.22] | 27 | −0.56 [−3.94, 2.83] | −11.86 [−16.40, −7.31] | −6.28 [−11.96, −0.61] |
| CDS Achievement | 12 weeks | 26 | −9.00 [−12.91, −5.09] | 23 | −4.30 [−7.80, −0.81] | −4.70 [−9.80, 0.41] | 2.07 [−4.19, 8.33] |
| PIT Negative | 6 weeks | 29 | −4.83 [−7.97, −1.68] | 27 | −2.74 [−4.80, −0.68] | −2.09 [−5.77, 1.60] | −2.69 [−6.96, 1.58] |
| PIT Negative | 12 weeks | 26 | −6.65 [−9.43, −3.88] | 23 | −4.61 [−7.33, −1.89] | −2.05 [−5.83, 1.74] | −1.71 [−6.70, 3.28] |
| PIT Positive | 6 weeks | 29 | 2.14 [−0.37, 4.64] | 27 | 2.19 [−1.32, 5.69] | −0.05 [−4.26, 4.17] | 2.10 [−1.91, 6.10] |
| PIT Positive | 12 weeks | 26 | 1.92 [−1.03, 4.88] | 23 | 1.30 [−3.13, 5.74] | 0.62 [−4.59, 5.83] | 2.36 [−2.38, 7.10] |
| RTQ-10 | 6 weeks | 29 | −2.76 [−5.17, −0.35] | 27 | −3.07 [−6.34, 0.19] | 0.32 [−3.66, 4.29] | −2.50 [−7.40, 2.41] |
| RTQ-10 | 12 weeks | 26 | −7.00 [−10.71, −3.29] | 23 | −3.83 [−6.50, −1.16] | −3.17 [−7.64, 1.29] | −5.96 [−11.23, −0.70] |
| ReQoL-20 | 6 weeks | 29 | 10.17 [5.97, 14.38] | 27 | 4.41 [0.56, 8.25] | 5.77 [0.20, 11.33] | 4.98 [−2.38, 12.35] |
| ReQoL-20 | 12 weeks | 26 | 11.15 [5.33, 16.98] | 23 | 6.43 [1.55, 11.31] | 4.72 [−2.68, 12.12] | 3.27 [−4.80, 11.34] |

*Note.* Changes are endpoint minus baseline among complete pairs, with t-based CIs. Between-arm differences are CURED minus control with Welch–Satterthwaite CIs. Endpoint comparisons use all scoreable observations ($n$ in Table S6), not only paired cases. Scores retain their raw direction. Paired subsets and estimands differ from the baseline-adjusted contrasts in Table 3 and can yield different directions.

#### Table S10

*Weekly PHQ9 and Available Mood Slider Descriptive Statistics*

| Measure | Visit | Arm | $n$ | $M$ | $SD$ |
|---|---|---|---|---|---|
| PHQ-9 | Week 1 | CURED | 29 | 13.38 | 5.30 |
| PHQ-9 | Week 1 | Control | 25 | 13.16 | 4.81 |
| PHQ-9 | Week 2 | CURED | 27 | 12.19 | 4.76 |
| PHQ-9 | Week 2 | Control | 26 | 12.27 | 4.04 |
| PHQ-9 | Week 3 | CURED | 28 | 11.96 | 5.41 |
| PHQ-9 | Week 3 | Control | 26 | 13.31 | 5.06 |
| PHQ-9 | Week 4 | CURED | 27 | 10.22 | 5.01 |
| PHQ-9 | Week 4 | Control | 24 | 12.12 | 5.53 |
| PHQ-9 | Week 5 | CURED | 25 | 9.52 | 5.13 |
| PHQ-9 | Week 5 | Control | 23 | 10.52 | 5.86 |
| Sad-to-happy mood slider | Week 1 | CURED | 29 | 36.83 | 19.24 |
| Sad-to-happy mood slider | Week 1 | Control | 25 | 34.60 | 14.96 |
| Sad-to-happy mood slider | Week 2 | CURED | 27 | 38.48 | 18.55 |
| Sad-to-happy mood slider | Week 2 | Control | 26 | 38.77 | 17.01 |
| Sad-to-happy mood slider | Week 3 | CURED | 28 | 40.29 | 22.68 |
| Sad-to-happy mood slider | Week 3 | Control | 26 | 40.69 | 18.77 |
| Sad-to-happy mood slider | Week 4 | CURED | 27 | 45.26 | 21.86 |
| Sad-to-happy mood slider | Week 4 | Control | 24 | 39.50 | 15.28 |
| Sad-to-happy mood slider | Week 5 | CURED | 25 | 44.44 | 22.33 |
| Sad-to-happy mood slider | Week 5 | Control | 23 | 48.00 | 17.31 |

*Note.* These are observed weekly summaries, not trajectory or dose-response models. The exported 0–100 sad-to-happy slider is one item and is not equivalent to the three separately planned happiness, sadness and anxiety VAS measures; its anchors/direction require confirmation before interpretation.

#### Table S11

*CEQ Reliability and Exploratory Differences in Change*

| Subscale | $\alpha$ baseline | $\alpha$ 6 weeks | Model $n$ | Observed records | Change $b$ | $SE$ | Satterthwaite $df$ | $b$ [95% CI] |
|---|---|---|---|---|---|---|---|---|
| Credibility | .78 | .94 | 59 | 115 | 1.35 | 0.53 | 56.36 | [0.28, 2.41] |
| Expectancy | .91 | .95 | 59 | 115 | 1.43 | 0.48 | 54.92 | [0.46, 2.41] |

*Note.* Subscale alpha pools arms at each occasion (baseline $n = 59$; six weeks $n = 56$). Separate CEQ models include allocation, baseline/post-treatment occasion, their interaction and a participant random intercept and use REML. $b$ is the CURED-minus-control difference in change, not a clinical-outcome baseline-adjusted endpoint contrast. CIs use model coefficients, SEs and Satterthwaite $df$. Credibility is the complete mean of modified CEQ items 1–3; expectancy is the complete mean of items 4–6, all scored 1–9. Small-sample three-item reliability estimates require cautious interpretation.

#### Table S12

*Future Use and Global Rating of Change Responses*

| Measure | Visit | Response | CURED $n/N$ (%) | Control $n/N$ (%) |
|---|---|---|---|---|
| Future use | 12 weeks | Yes | 8/26 (30.8%) | 6/23 (26.1%) |
| Future use | 12 weeks | No | 4/26 (15.4%) | 9/23 (39.1%) |
| Future use | 12 weeks | Maybe | 14/26 (53.8%) | 8/23 (34.8%) |
| Global change | 6 weeks | Better | 14/29 (48.3%) | 8/27 (29.6%) |
| Global change | 6 weeks | Same | 14/29 (48.3%) | 15/27 (55.6%) |
| Global change | 6 weeks | Worse | 1/29 (3.4%) | 4/27 (14.8%) |
| Global change | 12 weeks | Better | 15/26 (57.7%) | 9/23 (39.1%) |
| Global change | 12 weeks | Same | 11/26 (42.3%) | 13/23 (56.5%) |
| Global change | 12 weeks | Worse | 0/26 (0.0%) | 1/23 (4.3%) |

*Note.* Future use is a categorical response, not a numerical likelihood score. The six-week Global Rating of Change was scheduled; its twelve-week administration was additional to the published schedule.

#### Table S13

*SST Valid Response Counts*

| Visit | Arm | Records $n$ | Index $n$ | Fewer than 6 valid | Median valid | Valid range |
|---|---|---|---|---|---|---|
| Baseline | CURED | 30 | 29 | 6 | 8.0 | [0, 12] |
| Baseline | Control | 29 | 28 | 3 | 9.0 | [0, 12] |
| Week 1 | CURED | 26 | 26 | 2 | 10.0 | [5, 12] |
| Week 1 | Control | 25 | 24 | 1 | 10.0 | [0, 12] |
| Week 2 | CURED | 26 | 26 | 3 | 10.0 | [5, 12] |
| Week 2 | Control | 25 | 25 | 1 | 9.0 | [4, 12] |
| Week 3 | CURED | 28 | 28 | 2 | 10.0 | [3, 12] |
| Week 3 | Control | 26 | 25 | 0 | 9.5 | [0, 12] |
| Week 4 | CURED | 26 | 24 | 0 | 11.0 | [0, 12] |
| Week 4 | Control | 24 | 24 | 4 | 10.0 | [2, 12] |
| Week 5 | CURED | 25 | 25 | 2 | 10.0 | [5, 12] |
| Week 5 | Control | 24 | 24 | 1 | 10.5 | [4, 12] |
| 6 weeks | CURED | 29 | 29 | 2 | 10.0 | [4, 12] |
| 6 weeks | Control | 26 | 26 | 1 | 10.5 | [5, 12] |
| 12 weeks | CURED | 26 | 26 | 1 | 10.5 | [5, 12] |
| 12 weeks | Control | 23 | 21 | 3 | 10.0 | [0, 12] |

*Note.* Valid counts include only positive plus negative scored responses; invalid responses are excluded. A score requires at least one valid response. Across all assessments, 32 scoreable records have fewer than six valid responses; eight further records have none and cannot be scored.

**Table S14**

*Adverse Events and Researcher Unblinding Incidents by Randomised Allocation*

| Indicator | CURED | Control | Overall |
|---|---|---|---|
| Non-serious adverse events | 5 | 4 | 9 |
| Serious adverse events | 0 | 0 | 0 |
| Participants with >1 adverse event | 0 | 0 | 0 |
| Mild events at reporting | 4 | 3 | 7 |
| Moderate events at reporting | 1 | 1 | 2 |
| Events judged related to the study | 0 | 0 | 0 |
| Researcher unblinding incidents | 1 | 2 | 3 |

*Note.* All values are counts. Adverse-event severity and relatedness summarise Table S15. Severity categories refer to the grade recorded at reporting. One CURED event graded moderate at reporting had earlier severe symptoms; it is counted once among moderate events, rather than as an additional event. All nine formally recorded events were classified as non-serious and unrelated to the study. Researcher unblinding counts are retained from the incident summary in Table S16.

**Table S15**

*Adverse Events Recorded During the Trial*

| Entry and arm | Event | Recorded severity | Seriousness | Relatedness | Management and status at the last recorded update |
| --- | --- | --- | --- | --- | --- |
| AE01 CURED | Food poisoning requiring medical attention. | Mild | Non-serious | Not related | Medical attention received; recorded as recovered. |
| AE02 CURED | Mood deterioration attributed to personal circumstances. | Mild | Non-serious | Not related | Relatedness and coping reviewed; participant described the situation manageable and did not request additional support. |
| AE03 CURED | Planned surgery for a pre-existing joint condition, followed by wound infection, pain and functional limitations. | Moderate at reporting; earlier severe symptoms recorded | Non-serious | Not related | Rehabilitation planned; continuing pain and limitations documented at reporting. Participant wanted to continue participation and confirmed that trial procedures do not affect recovery negatively. |
| AE04 Control | Sinusitis illness assessed in an emergency department. | Mild | Non-serious | Not related | Medical assessment received; recorded as recovered. |
| AE05 CURED | Increased anxiety attributed to an external stressor (issue about a housing change). | Mild | Non-serious | Not related | GP-prescribed medication initiated; participation continued; symptoms described as stabilised at six weeks. |
| AE06 Control | Decline in mood following an undisclosed external incident. | Mild | Non-serious | Not related | Safety and wellbeing checked; participation continued in line with participant’s request; recovery status was estimated. |
| AE07 Control | Stress and sleep difficulties associated with personal circumstances and ongoing depressive symptoms. | Mild | Non-serious | Not related | Support resources supplied; follow-up and further contact agreed. Stabilisation reported in the following contacts. |
| AE08 Control | Acute physical illness requiring emergency assessment and antibiotics, with temporary mood deterioration. | Moderate | Non-serious | Not related | Medical treatment received; tasks briefly delayed, then resumed; recorded as recovered. |
| AE09 CURED | Mood deterioration attributed to personal circumstances. | Mild | Non-serious | Not related | Relatedness and coping reviewed; described as manageable; additional support not requested. |

**Table S16**

*Protocol Deviations and Other Logged Procedural Incidents*

| Type of logged incident | Incidents *n* | Participants *n* | What was recorded | Action and interpretation |
| --- | --- | --- | --- | --- |
| Actual or suspected researcher unblinding | 3 | 3 | Participant questions revealed or suggested allocation in three cases. | Two records document transfer to another blinded researcher; the third documents referral to the study team. |
| First session completed before the orientation call | 3 | 3 | The first booklet was completed independently before the planned introductory call. | The introductory call and imagery practice were subsequently conducted, or the deviation was discussed with the study lead. |
| Booklet delivery, loss or delayed start | 5 | 5 | Undelivered, delayed or lost packages affected access; in some cases an assessment was completed without its training session. | Replacement or electronic materials were used where documented; one record states no data were lost. Other remedial actions were incompletely recorded. |
| Assessment administration, identification or ordering | 6 | 6 | Missed questionnaire dispatch in two cases; one wrong identifier with repeated SST forms; one repeated visit survey; and two assessments completed before training. | Reminders, tracking or researcher handover were documented where applicable. |
| Training or main-assessment timing changes | 8 | 8 | One delay to training and post-treatment assessment; seven changes to the timing of 12-week follow-up. | Assessments were retained or completed when contact was possible. |
| Delayed or missed week-three check-in | 2 | 2 | One call occurred in week four; one was missed despite further contact attempts, followed by confirmed withdrawal for personal reasons. | The delayed call was completed; reminders and support resources were sent in the missed-call case. |
| Concomitant medication initiated | 1 | 1 | An antidepressant was initiated during participation. | Participation continued. This is a concomitant-treatment change and is not automatically a protocol violation. |
| Total | 28 | 24 | Distinct logged incidents after removal of two duplicate entries. | Participant counts overlap across categories. |

*Note.* The resulting 28 incidents involved 24 participants. Categories were regrouped descriptively for reporting and are mutually exclusive for incidents; participants can appear in several categories. Three actual or suspected researcher-unblinding incidents affected three participant cases (3/59, 5.1%).
