## Supplementary material for "Feasibility, Acceptability and Safety of Cognitive Bias Modification Utilised to Rectify Errors for Depression (CURED): A Double-Blind Randomised Controlled Trial": CONSORT Checklist

### CONSORT feasibility checklist

**CURED trial** — Submission manuscript

Page references use the numbers printed at the bottom right of the submission PDF. Table 3 spans pp. 36–40. The Figures section spans pp. 41–43. Supplementary references use section, table or figure labels from version (6).

Reporting items adapted from Eldridge et al. (2016), CONSORT extension for randomised pilot and feasibility trials.

| Item | Reporting item | Printed page(s) | Location or reporting note |
| --- | --- | --- | --- |
| **Title and abstract** | | | |
| **1a** | Feasibility and randomisation in the title | Title p. 1 | The title identifies feasibility and describes the randomised trial design. |
| **1b** | Structured abstract | p. 3 | Background, Methods, Results and Conclusions. |
| **Introduction** | | | |
| **2a** | Background and rationale for feasibility work and a definitive trial | pp. 5–6 | The background covers interpretation bias in depression and why CURED was developed. |
| **2b** | Trial objectives | p. 6 | Feasibility objectives and the evaluation of candidate outcome measures. |
| **Methods** | | | |
| **3a** | Study design and allocation ratio | pp. 6–7 | Single-site, double-blind, parallel-group feasibility trial with 1:1 allocation. |
| **3b** | Important changes to trial procedures and reasons | pp. 10, 12 | Recruitment pause in Procedures (p. 10). Measure availability under Evaluation of outcome measures (p. 12). |
| **4a** | Eligibility | p. 7 | Full criteria in Supplementary Methods S1. |
| **4b** | Study setting and data collection | pp. 6–7, 9–10 | King’s College London coordination, remote assessment and the methods of data collection. |
| **4c** | Identification and consent of participants | pp. 9–10 | Recruitment routes, participant information, electronic consent and screening. |
| **5** | Interventions and their delivery | pp. 8, 10 | Training and matched control booklets. Example items are in Figures S1 and S2. |
| **6a** | Measures for each objective and their timing | pp. 8–12 | Supplementary Methods S2 and Table S1 give measure descriptions and the schedule. |
| **6b** | Changes to planned measurements and reasons | pp. 11–12 | Data Analysis and Evaluation of outcome measures (pp. 11–12). |
| **6c** | Prespecified criteria for progression, where applicable | — | Adherence threshold on p. 11. See item 22a for implications for a definitive trial. |
| **7a** | Rationale for sample size | p. 7 | Target of 60 participants to inform pilot-trial design parameters. |
| **7b** | Interim analyses or stopping guidelines, if applicable | — | Recruitment pause in Procedures (p. 10). |

| Item | Reporting item | Printed page(s) | Location or reporting note |
| --- | --- | --- | --- |
| **8a** | Sequence generation | p. 7 | A separate team generated the sequence in Excel using stratified block randomisation. |
| **8b** | Type of randomisation and restrictions | p. 7 | Stratified block randomisation and stratification factors (p. 7). |
| **9** | Concealment of the allocation sequence | p. 7 | Restricted access to the allocation list and distribution of coded, opaque envelopes. |
| **10** | Roles in sequence generation, enrolment and assignment | pp. 7, 9–10 | Sequence generation in Randomisation and blinding. Enrolment in Procedures. |
| **11a** | Blinding after assignment | pp. 6–8 | Masking procedures, restricted allocation access and participant instructions. |
| **11b** | Similarity of the assigned conditions | p. 8 | Matched booklet format, procedures and imagery instructions. |
| **12a** | Analysis methods by objective | pp. 10–12 | Details of the exploratory outcome models are in Supplementary Methods S3. |
| **12b** | Additional analysis methods in the standard checklist | — | Item is not applicable in the feasibility extension. |
| **Results** | | | |
| **13a** | Flow from enquiry through allocation and assessment | pp. 12–13, 15–16<br>Figures p. 41 | Figure 1 and Table 2 (p. 35) give the flow. Supplementary Tables S2–S4 give assessment and documented training counts. |
| **13b** | Post-randomisation losses and reasons | p. 13<br>Figures p. 41 | Follow-up counts by arm in Figure 1. |
| **14a** | Dates of recruitment and follow-up | pp. 9–10 | Recruitment start, pause and final follow-up dates in Procedures. |
| **14b** | Reason the trial ended or stopped | — | Recruitment pause in Procedures (p. 10). Achieved sample in Feasibility Results (pp. 12–13). |
| **15** | Baseline characteristics by arm | pp. 33–34 | Table 1. The sample is summarised on p. 12. |
| **16** | Denominators in the analyses | pp. 12–16<br>Table 3 pp. 36–40 | Outcome-specific counts. Supplementary Tables S2, S6–S8 and S11–S12 give further denominators. |
| **17a** | Findings by objective and their precision | pp. 12–16, 18, 35<br>Table 3 pp. 36–40<br>Figures pp. 42–43 | Feasibility estimates are in Table 2 and the supplement. Table 3 gives outcome estimates and Figure 2 shows trajectories. |
| **17b** | Absolute and relative measures for binary outcomes | — | Item is not applicable in the feasibility extension. |
| **18** | Other analyses relevant to a definitive trial | pp. 13–16, 18<br>Table 3 pp. 36–40 | Post hoc adherence and blinding analyses, exploratory outcome contrasts and assessments of outcome suitability. |
| **19** | Harms by allocation | pp. 14, 17–18 | Adverse events by arm, with summary and details in Supplementary Tables S14–S15. |
| **19a** | Other unintended consequences | pp. 13–14, 17 | Check-in concerns and logged procedural incidents. See Supplementary Table S16 for protocol deviations. |

| Item | Reporting item | Printed page(s) | Location or reporting note |
| --- | --- | --- | --- |
| **Discussion** | | | |
| **20** | Limitations and remaining uncertainty | pp. 16–18, 20–21 | Recruitment pause, harms ascertainment, comparator credibility, sample and follow-up. |
| **21** | Applicability to a definitive trial | pp. 16, 18–21 | Recruitment planning, comparator and outcome choice, and the applicability of booklet delivery to digital delivery. |
| **22** | Interpretation in light of feasibility objectives, harms and existing evidence | pp. 16–21 | Feasibility, acceptability, harm monitoring and exploratory findings are discussed. |
| **22a** | Implications for progression and proposed refinements | pp. 17–21 | Proposed refinements to comparator selection, outcome choice, delivery, follow-up and safety monitoring. |
| **Other information** | | | |
| **23** | Trial registry and identifier | pp. 3, 7 | ISRCTN51689816. Registration date on p. 7. |
| **24** | Access to the published protocol | p. 7 | The published CURED protocol is cited in Methods. |
| **25** | Funding and role of funders | p. 22 | Financial Support begins on p. 22. Funding sources and roles are given on p. 22. |
| **26** | Ethical approval and reference number | p. 7 | London–Fulham Research Ethics Committee, reference 24/LO/0855. |
